# Dengue serotype shifts and lineage dynamics at two hospitals in Bangladesh, 2019-2025: a retrospective genomic study

**DOI:** 10.64898/2026.12.24.26371404

**Authors:** Sudipta Deb Nath, Saffat Reaz, Arif Mohammad Tanmoy, Jaasia Momtahena Hafsa, Hafizur Rahman, Apurba Rajib Malaker, Himadree Sarkar, Adittya Arefin, Deb Purna Keya, Asma Jahan Monika, Mohammed Reaz Mobarak, Mirza Md. Ziaul Islam, Nicol Janecko, Samir Kumar Saha, Amira A Roess, Yogesh Hooda, Senjuti Saha

## Abstract

**Background:** Bangladesh has become hyperendemic region for dengue, with increasingly large outbreaks accompanied by shifts in predominant serotype identified. Whether viral lineages persist across outbreaks or change when a serotype re-emerges remains poorly understood.

**Methods:** We retrospectively analysed routine dengue -diagnostic results and stored serum samples from an urban paediatric hospital and a rural general hospital in Bangladesh between 2019-25. Selected NS1-positive samples underwent RT-qPCR-based serotyping, whole-genome sequencing, and phylogenetic analyses. We evaluated a direct-serum serotyping approach, developed a DENV3-specific sequencing primer scheme using locally generated genomes and examined envelope protein diversity relative to dengue vaccine reference strains.

**Results:** Of 84,674 samples tested, 7782 (9.2%) were positive for NS1 and/or IgM. We successfully serotyped 1619 of 1961 selected samples and analysed 122 genomes. Direct-serum serotyping was successful in 1071 of 1384 (77.4%) samples, compared with 548 of 577 (95.0%) following RNA extraction. DENV3 accounted for 503 of 505 (99.6%) serotyped samples during 2020-22, whereas DENV2 predominated in 2023 samples (306/415, 73.7%). All four serotypes were detected annually from 2023 onwards, and the proportion of DENV3 increased from 25.1% in 2023 to 44.3% in 2025. DENV3 lineage 3I_A.2 was detected every year, accounting for 67 of 69 DENV3 genomes. Eleven of 12 DENV2 genomes collected before 2023 were assigned to 2II_F.1.1.2, whereas all 28 collected from 2023 onwards were assigned to 2II_F.1.1. Both predominant lineage groups exhibited limited envelope protein diversity but contained conserved differences from vaccine reference strains. Newly developed sequencing scheme improved genome coverage above 90% in all eight re-sequenced DENV3 samples.

**Conclusion:** The renewed increase in DENV3 coincided with continued detection of the same lineage, whereas DENV2 exhibited temporal changes in lineage assignments. Genomic characterisation across successive dengue seasons reveals evolutionary dynamics that serotyping alone cannot resolve, with implications for understanding recurrent dengue outbreaks in Bangladesh and the wider region.

## Introduction

Dengue has become a major public health challenge in Bangladesh. Since the first major recorded outbreak in 2000, the country has experienced increasingly large epidemics, with transmission extending beyond Dhaka to other parts of the country.^1^ All four dengue virus (DENV) serotypes have been documented, reflecting the emergence of hyperendemic transmission. In 2023, Bangladesh experienced one of the largest dengue outbreaks, with 321,179 reported cases and 1705 deaths.^1,2^ This outbreak coincided with a shift in the predominant circulating serotype from DENV3 to DENV2.

The circulation of multiple DENV serotypes complicates the epidemiology of dengue. Infection generally confers long-lasting immunity against the infecting serotype but only transient cross-protection against other serotypes. Subsequent infection with a different serotype can increase the risk of severe disease.^3^ Changes in the distribution of circulating serotypes, together with changes in population immunity, can therefore influence the magnitude and severity of successive outbreaks.

Within each serotype, DENV is further classified into genetically distinct genotypes and lineages. Genetic variation within a serotype can also contribute to differences in antigenicity.^4^ The re-emergence of a previously predominant serotype may reflect the persistence of an established lineage, the introduction of a genetically distinct lineage, or changes in the relative abundance of co-circulating lineages. Understanding these dynamics requires genomic characterisation of circulating viruses over successive dengue seasons.

Previous studies in Bangladesh have documented changes in serotype predominance and genetic diversity, including the emergence of DENV3 genotype I and the subsequent resurgence of DENV2.^5–11^ However, genomic data have largely been generated during individual outbreaks, limiting our understanding of the persistence and turnover of viral lineages over time. Furthermore, characterising the genetic diversity of locally circulating viruses is becoming increasingly relevant as dengue vaccines are being evaluated and introduced in endemic settings.^12,13^

In this study, we retrospectively analysed stored diagnostic serum samples collected at two hospitals in Bangladesh over seven consecutive years (2019–25) to investigate changes in DENV serotype distribution and lineage composition. Recognising the technical and resource constraints associated with molecular characterisation of dengue in endemic settings, we evaluated a simplified direct-serum serotyping approach and developed a sequencing primer scheme adapted to locally circulating DENV3. We also characterised envelope protein variation relative to reference strains used in dengue vaccines (TV005 and TAK-003) development.

## Methods

### Study design and setting

We conducted a retrospective study using routine dengue diagnostic data and residual serum samples collected between January 2019 and December 2025 at two hospitals in Bangladesh. Bangladesh Shishu Hospital and Institute (BSHI) is a 681-bed tertiary paediatric hospital in Dhaka (capital), while Kumudini Women’s Medical College and Hospital (KWMCH) is a 1050-bed general hospital serving children and adults in a predominantly rural area in Mirzapur, approximately 70 km northwest of Dhaka. The study size was determined by the availability of residual serum samples, without a formal sample size calculation.

### Diagnostic testing and selection for serotyping

Routine dengue testing was performed at the discretion of treating physicians, without a standardised testing protocol across study years, using commercially available lateral flow rapid diagnostic assays (Bioline Dengue Duo kit, cat no. 11FK46, Abbott, USA; Bioline Dengue IgG/IgM, cat no. 11FK10, Abbott, USA). Diagnostic data were obtained from the clinical microbiology laboratory records at both hospitals. Samples positive for dengue non-structural protein 1 (NS1) antigen, anti-dengue IgM antibodies, or both were classified as dengue positive for this study. Residual NS1-positive sera were stored at −80°C for subsequent molecular analyses.

All available NS1-positive sera collected in 2019 were selected for serotyping. From 2020 onwards, to prioritise samples more likely to yield sufficient viral RNA, laboratory personnel visually graded the intensity of the NS1 test band as faint, moderate, or strong, which was used as a qualitative indicator for sample selection. Samples with strong bands were selected for serotyping.

Serotyping was performed using reverse transcription quantitative PCR (RT-qPCR) with previously published serotype-specific primers and probes (table S1).^14^ To reduce sample processing time and reagent requirements, we adapted the serotyping workflow to test serum directly without a separate RNA extraction step. Direct-serum testing was introduced in 2021 and progressively adopted, accounting for all serotyping performed in 2024 and 2025 (table S2). We retrospectively evaluated the performance of the two approaches during 2021–23, when both methods were used (text S1). Detailed laboratory protocols and criteria for serotype assignment are provided in text S2.

### Genome sequencing and development of a DENV3 primer scheme

For whole-genome sequencing, we selected serotyped samples with Ct ≤ 27, targeting up to ten samples per serotype per year. Samples were allocated between the two hospitals in proportion to their respective contributions to each serotype in a given year. In 2023, four additional DENV3 samples from KWMCH were included as part of the initial evaluation of the sequencing protocol, before proportional sampling was implemented (table S5)

We initially employed the published pan-serotype DengueSeq amplicon sequencing protocol.^15^ Amplicon libraries were prepared using the COVIDSeq kit, with the reverse transcription step extended to 30 min, and sequenced on Illumina platforms using 150 bp paired-end sequencing (text S2).

During the initial evaluation, we observed recurring coverage gaps in DENV3 genomes, prompting us to develop a primer scheme adapted to locally circulating viruses. We performed unbiased RNA metagenomic sequencing of four DENV3-positive serum samples and used the resulting genomes to design 28 primer pairs with PrimalScheme.^16,17^ Following validation of target amplification by gel electrophoresis, we initially incorporated six newly designed primer pairs into the published DengueSeq scheme. To address additional coverage gaps, we subsequently evaluated the complete scheme, comprising 28 primer pairs distributed across two pools of 14 pairs each. Details of primer design, validation, sequencing optimisation, and primer sequences are provided in the appendix (figures S1–S2, tables S3 and S5, and text S2).

Consensus genomes were generated using CZ ID, and genomes with at least 90% reference coverage were retained for subsequent analyses (tables S3 and S6).^18^ Genotypes and lineages were assigned using Genome Detective and the hierarchical dengue virus lineage nomenclature (table S7).^19,20^

### Phylogenetic and envelope protein analyses

To contextualise the genomic diversity of DENV in Bangladesh, we compared genomes generated in this study with publicly available genomes downloaded from Nextstrain to construct time-scaled phylogenetic trees for each serotype.^21^ Inclusion criteria and number of genomes used are provided in text S2.

To further examine the evolutionary histories of the predominant DENV3 and DENV2 lineages in Bangladesh, we performed Bayesian phylogenetic analyses using BEAST v1.10.4, selecting 106 DENV3 and 79 DENV2 genomes from the corresponding clades.^22^ Analyses employed a general time-reversible substitution model with invariant sites and gamma-distributed rate variation, an uncorrelated lognormal relaxed molecular clock, and a Skygrid coalescent prior. Each Markov chain was run for 500 million states, with effective sample sizes greater than 200 considered acceptable. Country annotations on phylogenetic trees represent the reported locations of sample collection (table S8 and text S2).

Given the importance of the envelope (E) protein in antibody recognition, we examined amino acid diversity within the predominant DENV3 and DENV2 lineage groups identified in Bangladesh. This analysis included genomes generated in this study and publicly available genomes from Bangladesh with at least 90% coverage of both the genome and the E gene (table S9 and text S2). Amino acid diversity was quantified at each position using Shannon entropy, with zero indicating complete conservation and higher values indicating greater amino acid diversity. For DENV3, we additionally visualised amino acid variation over time using ESPript.^23^

To characterise differences between locally circulating viruses having at least 90% coverage of both the genome and the E gene and strains used in dengue vaccine development, we compared the E-protein sequences of all four serotypes with their corresponding TV005 and TAK-003 reference strains. For each amino acid position, we calculated the proportion of genomes differing from the reference sequence and mapped these differences onto the structural domains of the E protein (tables S10–S11 and text S2).^24–26^

### Statistical analysis

Dengue positivity was calculated as the proportion of samples testing positive among all samples tested, while the relative frequency of each serotype was calculated among successfully serotyped samples. Sequencing coverage and depth were summarised using medians and ranges. To assess whether the transition from extraction-based to direct-serum RT-qPCR might have affected serotyping outcomes, we conducted two logistic regression analysis, when both methods were used (text S2). Analyses were performed using GraphPad Prism v8.0 and IBM SPSS Statistics v25.

### Ethics

The study was approved by the institutional review boards of BSHI and the Child Health Research Foundation.

### Role of the funding source

The funders had no roles in study design, data collection, analysis, interpretation, writing, and the decision to submit.

## Results

### Dengue testing and serotyping at the two hospitals

Between 2019 and 2025, the participating laboratories recorded dengue testing of 84,674 samples, of which 7782 (9.2%) were positive for NS1 antigen, IgM antibody, or both, including 5437 samples positive for NS1 antigen (figure 1A). The number of samples tested varied considerably over the study period, declining from 11,538 in 2019 to 1167 in 2020, before reaching 22,709 in 2023. Despite these fluctuations in testing volume, annual positivity ranged from 6.8% to 11.8%.

**Figure 1.**
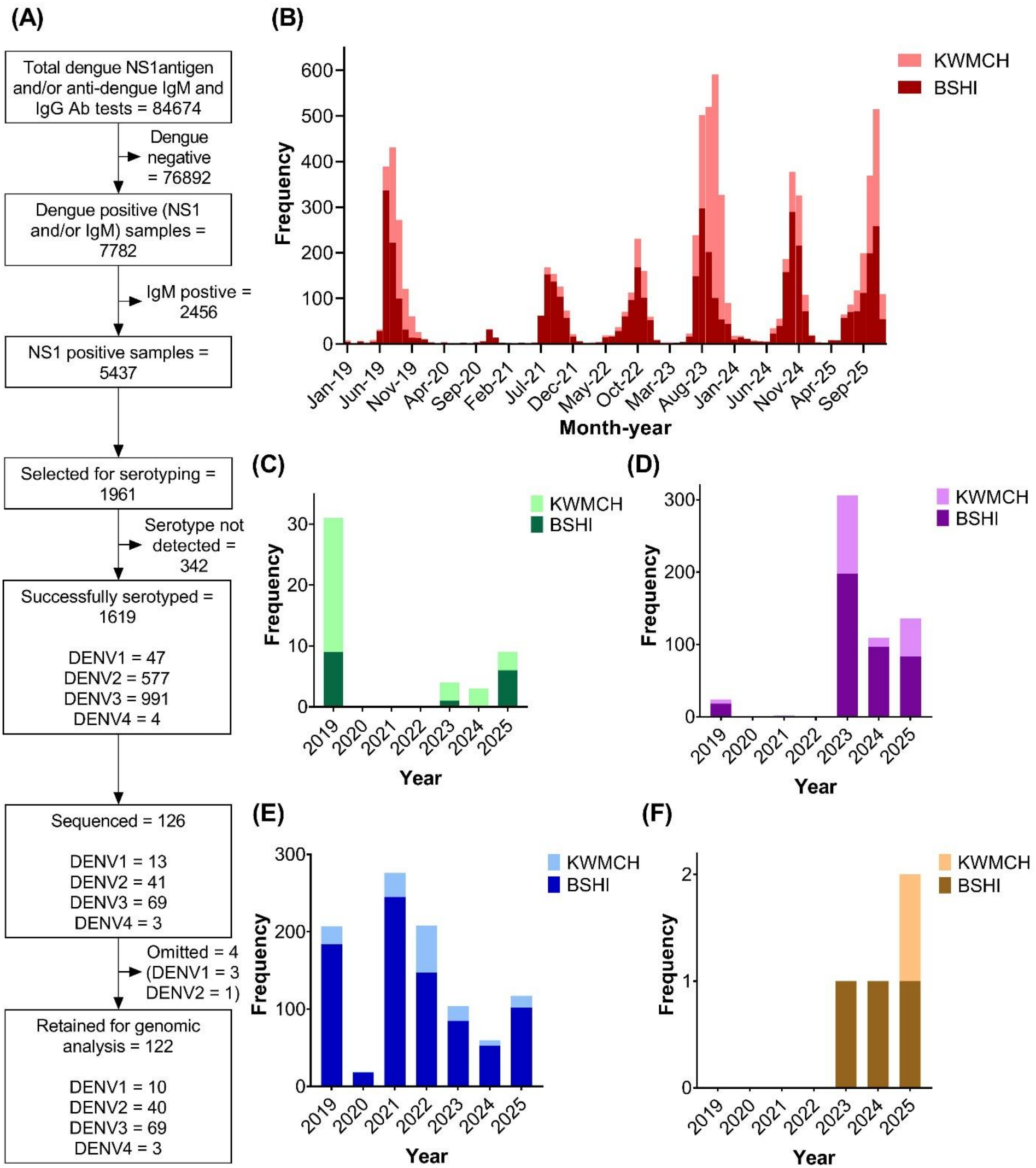
Study workflow, seasonal dengue detection, and serotype distribution at two hospitals in Bangladesh, 2019–2025. **(A)** Flow of samples from dengue diagnostic testing through serotyping to whole-genome sequencing. **(B)** Monthly number of dengue-positive samples, defined as positive for NS1 antigen and/or anti-dengue IgM antibody, at BSHI and KWMCH. **(C–F)** Annual distribution of samples assigned to each serotype at the two study sites: **(C)** DENV1, **(D)** DENV2, **(E)** DENV3, and **(F)** DENV4. BSHI, Bangladesh Shishu Hospital and Institute; KWMCH, Kumudini Women’s Medical College and Hospital.

Although dengue-positive samples were identified in every calendar month across the study period, detection followed a pronounced seasonal pattern at both hospitals (figure 1B). Between June and December, 95.9% and 98.4% of dengue-positive samples were identified at BSHI and KWMCH, respectively. At least 94% of positive samples were detected during these months in every study year except 2020, when this proportion was 72.4%.

Of the 5437 NS1-positive samples, 1961 were selected for serotyping, and a serotype was successfully identified in 1619 (82.6%) using previously published primers and probes (table S1). All four DENV serotypes were detected over the study period, with DENV3 accounting for 991 (61.2%) of the successfully serotyped samples, followed by DENV2 (577 [35.6%]), DENV1 (47 [2.9%]), and DENV4 (four [0.2%]). No sample tested positive for more than one serotype. Annual serotyping success ranged from 74.6% in 2022 to 100% in 2020, when only 19 samples were tested (table S2).

Direct-serum testing successfully identified a serotype in 77.4% (1071/1384) selected samples, compared with 95.0% (548/577) identification following RNA extraction. Direct-serum serotyping had higher odds of unsuccessful serotyping (adjusted odds ratio [aOR] 9.53, 95% CI 5.34–17.01) and a higher median Ct value (28.19, IQR 25.29–30.55) compared to extraction-based testing. Among 896 samples successfully serotyped as DENV2 or DENV3 during 2021–23, we found no evidence of association of the serotyping method with the relative detection of DENV3 (aOR 1.03, 95% CI 0.46–2.31) (text S1).

### Changes in the predominant serotype between 2019 and 2025

The distribution of DENV serotypes changed considerably over the seven-year study period. In 2019, DENV3 accounted for 207 of 262 (79.0%) successfully serotyped samples and remained predominant throughout 2020 - 2022, accounting for 503 of 505 (99.6%) serotyped samples. During these three years, the only other serotype detected was DENV2, which was identified in two samples in 2021 (table 1).

**Table 1.**
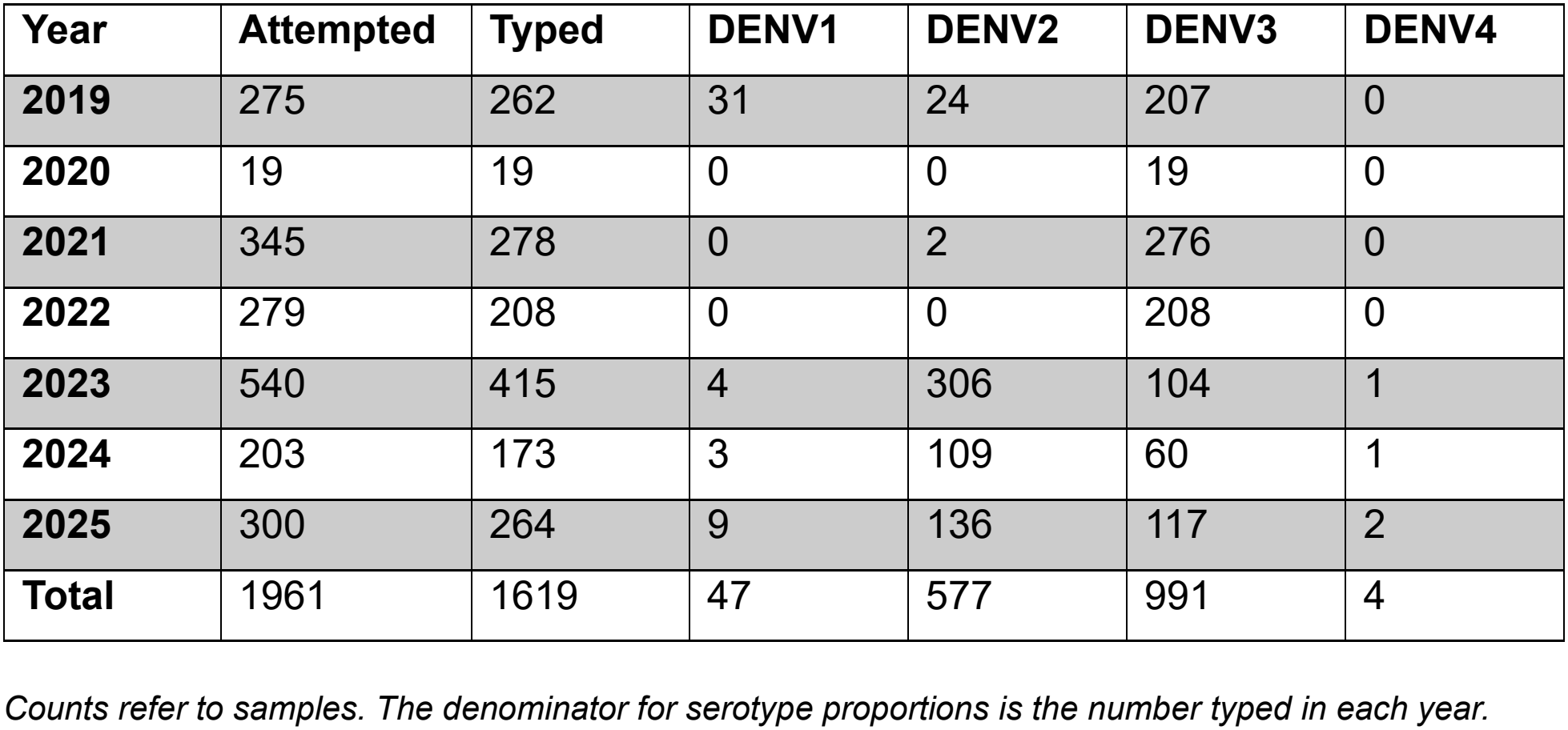
Serotype counts among successfully typed samples by year.

This pattern changed in 2023, when DENV2 became the predominant serotype, accounting for 306 of 415 (73.7%) successfully serotyped samples. Its relative frequency subsequently declined to 63.0% in 2024 and 51.5% in 2025. Over the same period, the proportion of samples identified as DENV3 increased from 25.1% in 2023 to 34.7% in 2024 and 44.3% in 2025. The shift in serotype predominance in 2023 was also accompanied by the renewed detection of DENV1 and the first detection of DENV4 during the study period, with all four serotypes subsequently detected in each year from 2023 to 2025 (table 1 and figure 1C-F).

### Development of a DENV3-specific sequencing scheme and recovery of DENV genomes

Whole-genome sequencing was performed on 126 samples representing all four serotypes. During the initial evaluation of the published DengueSeq protocol, we observed two recurring gaps in genome coverage in four DENV3 samples, spanning approximately nucleotide positions 1600–2120 and 2450–2750 (figure S1A). Unbiased RNA metagenomic sequencing yielded DENV3 genomes with coverage ranging from 98.8% to 99.7% (table S3), which were subsequently used to design a DENV3-specific amplicon primer scheme (table S4).

Incorporating six newly designed primer pairs into the published DengueSeq scheme recovered both of the previously missing genomic regions (figure S1C). Using this combined scheme, we generated an additional 51 DENV3 genomes. However, smaller coverage gaps persisted in 43 genomes, primarily around nucleotide positions 1450–1550, 4900–5200, 7700–8000, and 9850–10,150, resulting in genome coverage below 90% in eight samples (figure S2A). Resequencing these eight samples using the complete set of 28 newly designed primer pairs increased genome coverage above 90% in all eight (figure S2C).

Of the 126 genomes generated, four (three DENV1 and one DENV2) did not meet the minimum coverage threshold and were excluded from subsequent analyses. The final dataset comprised 122 genomes, including 69 DENV3, 40 DENV2, ten DENV1, and three DENV4 genomes (table S5). Four genomes were generated by metagenomic sequencing, while the remaining 118 were generated by amplicon sequencing. Among the amplicon-derived genomes, median genome coverage was 98.9% (range 90.1–99.7%), with 102 (86.4%) exceeding 95% coverage. Median sequencing depth was 7744× (range 1172–63 092×), although median depth was lower for DENV3 than for the other serotypes combined (2514× versus 9612×, table S6).

### Persistence of DENV3 lineage 3I_A.2 across seven consecutive years

Despite substantial changes in the relative frequency of DENV3, its lineage composition remained largely unchanged throughout the study period. Of the 69 DENV3 genomes generated, 67 (97.1%) belonged to lineage 3I_A.2, which was detected in all seven study years. Only two other DENV3 lineages were identified, 3III_B.3.1 in 2019 and 3III_B.3 in 2024 (figure 2A and table S7).

**Figure 2.**
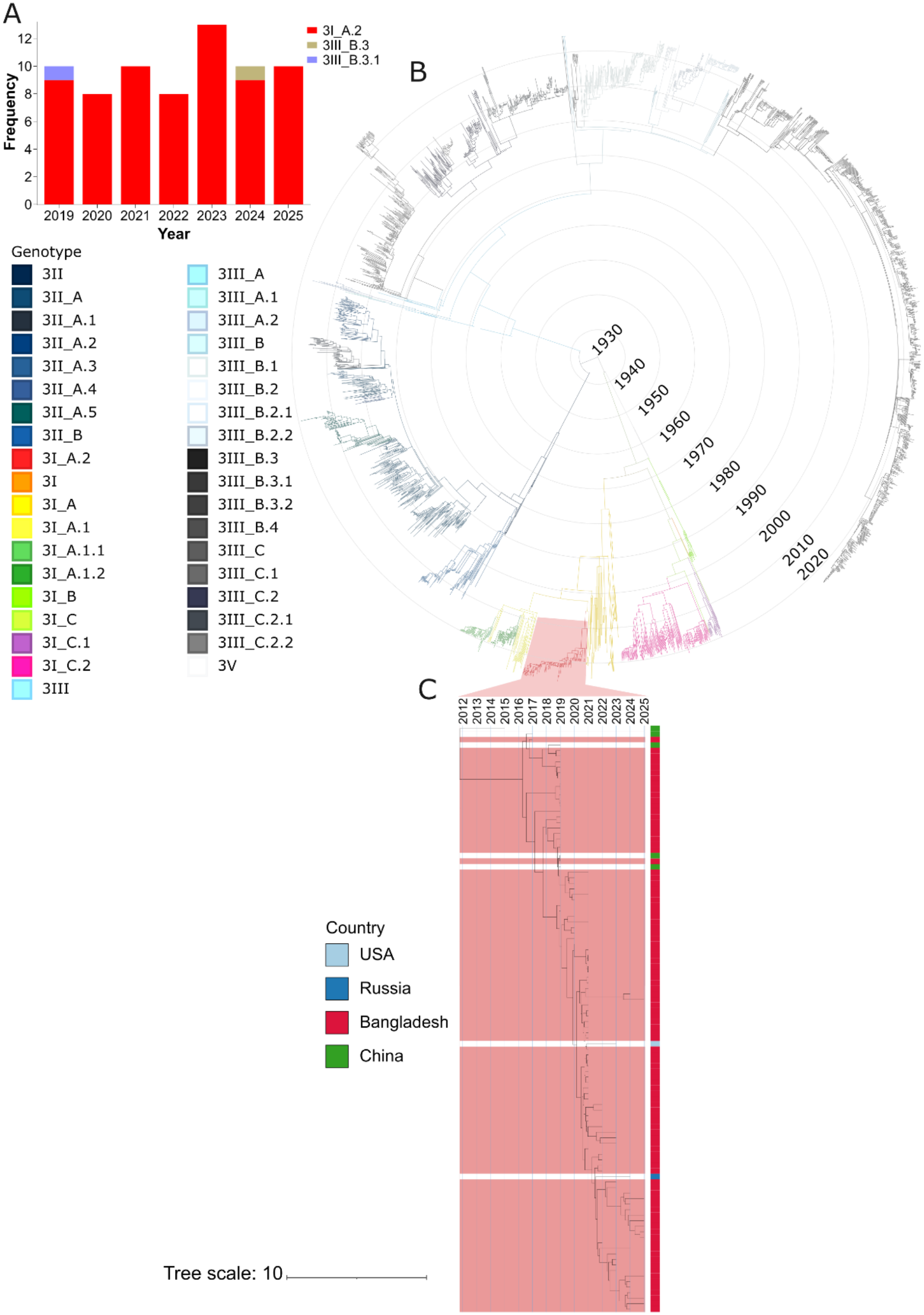
Lineage distribution and time-scaled phylogenetic analysis of DENV3. **(A)** Annual distribution of DENV3 lineages among the 69 genomes generated in this study. **(B)** Time-resolved maximum-likelihood phylogenetic tree of global DENV3 genomes generated using the Nextstrain workflow. Shading indicates the lineage 3I_A.2 subclade from which 106 sequences were selected for Bayesian phylogenetic analysis. **(C)** Maximum clade credibility tree of the 106 lineage 3I_A.2 sequences reconstructed using BEAST, comprising 99 genomes from Bangladesh, including 63 generated in this study, and seven genomes from other countries. Bangladeshi sequences are highlighted in red, and the adjacent colour strip indicates the country of sample collection. Geographic annotations are descriptive; no ancestral geographic state reconstruction was performed.

Notably, when DENV3 accounted for only 25.1% of successfully serotyped samples in 2023, all 13 DENV3 genomes generated that year belonged to lineage 3I_A.2. As the proportion of DENV3 subsequently increased, all ten DENV3 genomes generated in 2025 continued to belong to this lineage. To examine the evolutionary relationships of lineage 3I_A.2, we performed time-scaled phylogenetic reconstruction using 106 genomes, comprising 99 genomes from Bangladesh (63 generated in this study and 36 publicly available) and seven genomes sampled outside Bangladesh (table S8). Genomes from Bangladesh clustered with those sampled in China between 2015 and 2019 and with genomes from travellers sampled in the USA in 2023 and Russia in 2024 (figures 2B and 2C). The most recent common ancestor of the analysed clade was estimated to date to 2011.5 (95% highest posterior density [HPD] interval 2008.3–2014.8).

### Temporal changes in DENV2 lineage composition

The temporal pattern of DENV2 lineage compositions differed from that observed for DENV3. Of the 12 DENV2 genomes generated from samples collected in 2019 and 2021, 11 were assigned to lineage 2II_F.1.1.2 and one to lineage 2II_A.2.1. No DENV2 genomes were available from 2020 or 2022. Following the increase in DENV2 detections in 2023, all 28 genomes generated between 2023 and 2025 were assigned to lineage 2II_F.1.1 (figure 3A and table S7).

**Figure 3.**
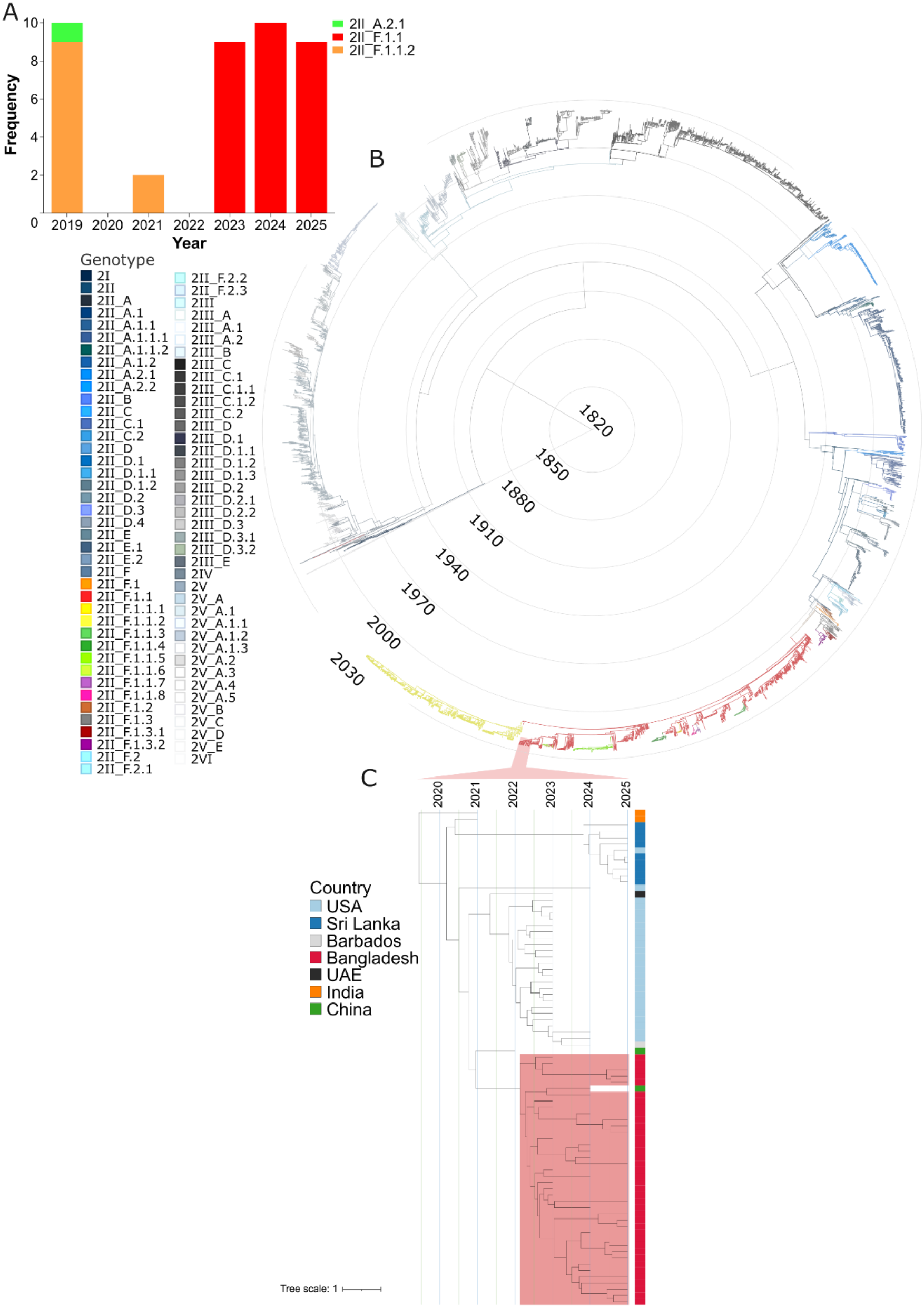
Lineage distribution and time-scaled phylogenetic analysis of DENV2. **(A)** Annual distribution of DENV2 lineages among the 40 genomes generated in this study. **(B)** Time-resolved maximum-likelihood phylogenetic tree of global DENV2 genomes generated using the Nextstrain workflow. Shading indicates the lineage 2II_F.1.1 subclade from which 79 sequences were selected for Bayesian phylogenetic analysis. **(C)** Maximum clade credibility tree of the 79 lineage 2II_F.1.1 sequences reconstructed using BEAST, comprising 39 genomes from Bangladesh, including 27 generated in this study, and 40 genomes from other countries. Bangladeshi sequences are highlighted in red, and the adjacent colour strip indicates the country of sample collection. Geographic annotations are descriptive; no ancestral geographic state reconstruction was performed.

Time-scaled phylogenetic reconstruction of lineage 2II_F.1.1 included 79 genomes, comprising 39 genomes from Bangladesh (27 generated in this study) and 40 genomes from other countries (table S8). Genomes from Bangladesh clustered most closely with genomes sampled in China in 2022 and 2024, within a broader clade that included genomes sampled in India in 2021, the United Arab Emirates in 2023, Barbados in 2024, the USA between 2023 and 2025, and Sri Lanka in 2025 (figures 3B and 3C). The most recent common ancestor of the analysed clade was estimated to date to 2019.3 (95% HPD interval 2018.1–2020.5).

The earlier DENV2 genomes assigned to lineage 2II_F.1.1.2 clustered with genomes sampled in Singapore, Brazil, Colombia, and the USA (figure S3B). The single genome assigned to lineage 2II_A.2.1 clustered with genomes sampled in Nepal in 2017 (figure S4B).

### Genomic diversity of DENV1 and DENV4

All ten DENV1 genomes generated in this study belonged to lineage 1III_A (figure S5A) and were distributed across three phylogenetic subclades (figures S5B and S5C). Two genomes from 2019 clustered with previously reported genomes from Bangladesh collected in 2017 and with genomes sampled in Seychelles, China, Réunion, Singapore, and Pakistan between 2016 and 2024. The remaining seven genomes from 2019 clustered with genomes sampled in China and Singapore in 2016. The single DENV1 genome generated from 2025 belonged to a separate subclade containing genomes sampled in India, China, Singapore, Nepal, and the Maldives between 2019 and 2024. Additionally, publicly available DENV1 genomes from Bangladesh collected in 2025 belonged to lineage 1I_K.1.1 and clustered with genomes sampled in China between 2023 and 2024 (figure S6B).

The three DENV4 genomes generated in this study, representing samples collected in 2023, 2024, and 2025, belonged to lineage 4II_A.1 (figure S7A) and clustered with genomes sampled in Malaysia between 2020 and 2022 and in China in 2021 (figures S7B and S7C).

### Envelope protein diversity and variation relative to vaccine reference strains

Despite their differing temporal patterns of lineage composition, both predominant DENV3 and DENV2 lineage groups exhibited limited amino acid diversity within the envelope protein. Among the 101 DENV3 genomes assigned to lineage 3I_A.2, the greatest amino acid diversity was observed at position 223 (figure S8A), where both threonine and isoleucine were detected throughout the study period, without a clear temporal trend (figure S8C and text S2). This residue was located within envelope domain II and was surface exposed in the predicted protein structure (figure S8B). Among the 39 DENV2 genomes assigned to lineage 2II_F.1.1, the greatest diversity was observed at position 432, within the stem region of the envelope protein (figure S9 and text S2).

Comparison of envelope protein sequences with the reference strains used in the development of TV005 and TAK-003 additionally included 15 DENV1 and four DENV4 genomes. Several amino acid differences were identified within envelope domain III (EDIII), including at residues previously investigated for their roles in antibody recognition or viral function (figure 4 and tables S9–S11).

**Figure 4.**
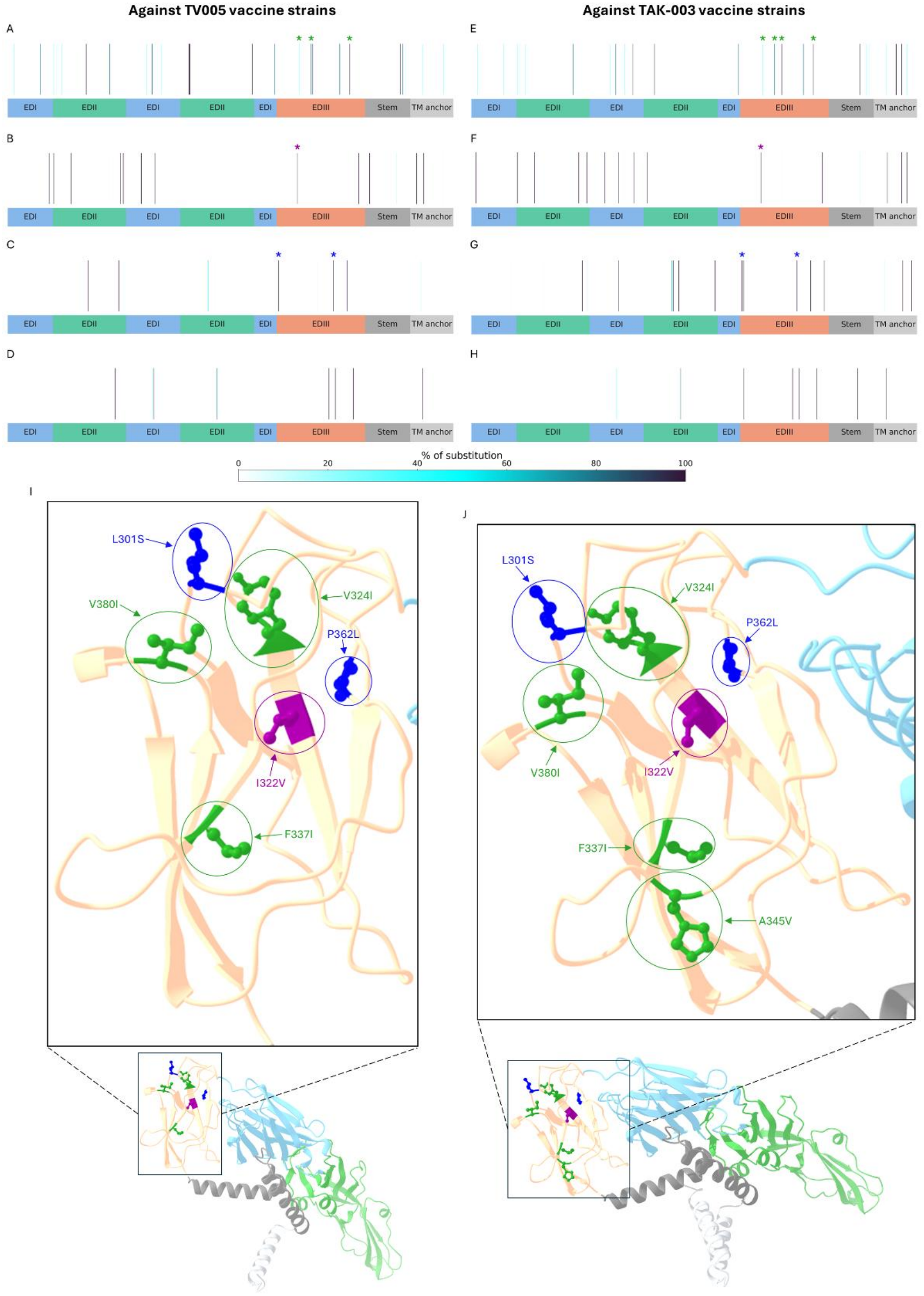
Envelope protein amino acid differences between circulating Bangladeshi DENV lineages and strains used in TV005 and TAK-003 vaccine development. **(A–D)** Amino acid differences relative to the TV005 reference strains for **(A)** DENV1, **(B)** DENV2, **(C)** DENV3, and **(D)** DENV4. **(E–H)** Corresponding differences relative to the TAK-003 reference strains for **(E)** DENV1, **(F)** DENV2, **(G)** DENV3, and **(H)** DENV4. The x-axis represents amino acid positions in the E protein of the respective reference strain, and the y-axis indicates the percentage of Bangladeshi sequences differing from that strain at each position. Asterisks indicate positions previously investigated for their potential roles in antibody recognition or viral function. **(I, J)** Expanded views of envelope domain III (EDIII) showing substitutions at previously investigated positions relative to the **(I)** TV005 and **(J)** TAK-003 reference strains. DENV1, DENV2, DENV3, and DENV4 are shown in green, purple, blue, and red, respectively. The complete list of substitutions and their frequencies is provided in table S11. ED, envelope domain; TM, transmembrane.

Relative to both vaccine reference strains, the L301S and P362L substitutions were identified in 101 (100%) and 100 (99.0%) of the 101 DENV3 genomes, respectively. Similarly, all 39 DENV2 genomes carried the I322V substitution. Among DENV1 genomes, some substitutions were lineage-associated, with F337I identified in all 12 genomes belonging to lineage 1III_A and V324I in all three genomes belonging to lineage 1I_K.1.1. All 15 DENV1 genomes carried V380I relative to both vaccine reference strains and A345V relative to the TAK-003 reference strain. A complete list of substitutions, their frequencies, and previously reported functional associations is provided in table S11.

## Discussion

Through a retrospective analysis of diagnostic specimens collected over seven consecutive years at two hospitals in Bangladesh, we characterised changes in DENV serotype distribution and the genetic diversity underlying these changes. Our findings revealed two distinct patterns of viral circulation. Despite substantial fluctuations in the relative frequency of DENV3, a single lineage remained predominant among the sequenced DENV3 genomes throughout the study period. For DENV2, however, lineage compositions differed between the earlier and later years of the study. These findings illustrate the additional insights that genomic characterisation can provide into the epidemiology of recurrent dengue outbreaks.

Previous studies in Bangladesh have documented the predominance of DENV3 genotype I during individual outbreaks and genetic differences between DENV2 viruses sampled several years apart.^5–10^ Our study extends these observations by examining viruses collected during the intervening years, including periods when a previously predominant serotype became less common. The continued detection of DENV3 lineage 3I_A.2 during the years of DENV2 predominance is particularly informative. As the proportion of DENV3 increased again between 2023 and 2025, the same lineage continued to account for the majority of DENV3 genomes. This pattern is consistent with sustained local transmission, repeated introductions of closely related viruses, or a combination of both.

The resurgence of DENV2 showed a different pattern, with a change in lineage composition between the periods preceding and following the 2023 outbreak. Although lineage 2II_F.1.1.2 is hierarchically nested within lineage 2II_F.1.1,^20^ the genomes from the two periods clustered within distinct phylogenetic branches. This change could reflect the introduction of a different viral lineage or the expansion of a previously circulating but unsampled lineage. The absence of DENV2 genomes from 2022 limits our ability to establish the timing of this transition.

Understanding these patterns is important in settings with recurrent dengue epidemics. Changes in population immunity, including the accumulation of individuals susceptible to a particular serotype, may allow that serotype to regain predominance without the emergence of a new viral lineage. Genetic changes within serotypes could also influence outbreak dynamics through differences in viral transmission or antigenic properties.^4,27^ Similar complexities have been documented elsewhere in the region. A decade-long study in Bali identified changes in serotype predominance and replacement of a DENV1 genotype, alongside the continued predominance of particular genotypes within other serotypes.^27^ Although our findings cannot establish whether particular viral lineages contributed to the magnitude of the 2023 outbreak in Bangladesh, they underscore the importance of investigating viral genetic diversity alongside population immunity and clinical outcomes.

The relevance of genetic diversity within serotypes extends to dengue vaccination. We observed limited amino acid diversity in the envelope proteins of the predominant DENV2 and DENV3 lineage groups, alongside several conserved differences relative to the reference strains used in TV005 and TAK-003 vaccine development. Some of these differences occurred at residues previously investigated for their roles in antibody recognition or viral function. However, amino acid substitutions alone do not provide sufficient evidence to infer changes in antigenicity or vaccine effectiveness.^28^ Our findings provide baseline genomic data for future immunological studies in Bangladesh, particularly neutralisation experiments using locally circulating viral lineages and sera from vaccine recipients.

The evolutionary histories of DENV in Bangladesh should also be considered in the context of regional circulation. Genotypic and clade changes had already been documented in Dhaka in 2017, before our study period.^29^ Our phylogenetic analyses identified relationships between genomes from Bangladesh and those sampled across South, Southeast, and East Asia, as well as other regions. Although these relationships are consistent with the geographic connectivity of circulating DENV lineages, the available genomic data cannot establish the origins or directions of viral movement. More representative sequencing across neighbouring countries, complemented by standardised lineage assignments and travel histories, would help distinguish sustained local transmission from repeated introductions.

Molecular characterisation of dengue viruses in endemic settings also requires approaches that can be implemented with limited laboratory resources. Our evaluation of direct-serum serotyping demonstrated the feasibility of identifying dengue serotypes without a separate RNA extraction step in a substantial proportion of selected specimens, although serotyping success was lower than with extraction-based testing. In parallel, the development of a locally adapted DENV3 sequencing scheme addressed limitations encountered with an existing sequencing protocol. Together, these findings highlight the importance of adapting molecular technologies to both the genetic diversity of locally circulating viruses and the practical constraints of laboratories in endemic settings. Further evaluation of their performance, costs, and processing times across different settings would help establish their broader applicability.

Our study should be considered within the context of several limitations. First, the retrospective use of residual diagnostic specimens from two hospitals serving distinct patient populations limits the generalisability of our findings. Testing was clinician-directed, and the threshold for requesting dengue tests may have varied across seasons and years. During peak dengue seasons, testing may have been undertaken more broadly among patients presenting with febrile illness to rule out dengue, potentially influencing the observed test positivity. Furthermore, our dataset might not have captured all dengue diagnostic tests performed across different hospital departments, including outpatient services. Changes in healthcare-seeking behaviour and diagnostic testing practices, particularly during the COVID-19 pandemic, which may also have influenced the number and characteristics of patients tested. Consequently, observed changes in dengue detection and positivity reflect a combination of underlying disease occurrence, testing practices, and sample ascertainment, and cannot be used to estimate population-level incidence.

Second, from 2020 onwards, preferential inclusion of samples with strong NS1 bands excluded weaker reactions. Visual grading is subjective, and the relationship between band intensity and RNA recovery could vary by stage of illness or serotype. This change also limits comparisons with 2019. The transition from extraction-based to direct-serum RT-qPCR introduced an additional potential source of selection bias, as direct testing resulted in a higher proportion of samples for which a serotype could not be identified. Although we found no evidence of differences in the relative detection of DENV2 and DENV3 between methods among successfully serotyped samples, the precision of our estimates was limited, and differential loss of particular serotypes among unsuccessfully typed samples cannot be excluded.

Third, the selection of specimens for sequencing based on Ct values and annual sampling targets limits our ability to infer the population-level frequencies of individual lineages. The small numbers of DENV1 and DENV4 genomes and uneven geographical and temporal representation of publicly available genomes also limit phylogenetic interpretation. Finally, the absence of linked clinical outcomes and immunological data precluded assessment of associations between viral lineages, previous dengue exposure, and disease severity.

Despite these limitations, the contrasting lineage dynamics of DENV2 and DENV3 illustrate the importance of characterising viruses across successive dengue seasons, including periods when individual serotypes are less common. The relevance of these findings is underscored by the renewed predominance of DENV3 in Bangladesh, which accounted for 80.4% of identified serotypes reported by WHO in November 2026.^30^ Whether the same DENV3 lineage continues to predominate during this resurgence remains an important question. Retaining diagnostic specimens and systematically characterising DENV genomes across successive seasons and geographical settings could help distinguish the continued circulation of established lineages from changes in lineage composition, improving our understanding of recurrent dengue epidemics in Bangladesh and the wider region.

## Author Contributions

SDN contributed to coordination, data generation, data analysis, and manuscript writing and revision. SR contributed to data generation, data analysis, and manuscript writing. AMT contributed to data analysis and manuscript review. JMH contributed to data curation and data generation. HR contributed to data curation. ARM and DPK contributed to data generation. HS, AA, and AJM contributed to data analysis. MRM, MMZI, NJ, SKS, and AAR contributed to planning and manuscript review. YH and SS conceptualized, developed, and implemented the study and contributed to manuscript review. All authors have access to all the data reported in the study. YH and SS accessed and verified the data. All authors have read and agreed to the published version of the manuscript.

## Declaration of interests

The authors declare no competing interests.

## Data availability

Whole-genome sequencing consensus genomes of 122 DENV samples (122 amplicon-based and four metagenomic-based) have been deposited in the European Nucleotide Archive (ENA) under project accession PRJEB132710. The study’s de-identified dataset is available from the corresponding author upon reasonable request.

## Funding

GMU College of Public Health Pilot Grants Program; BBSRC

## Acknowledgments

Authors would like to thank Humayun Kabir, Md. Rasel Mahmud, Md. Reaz Hossain Khan, Mst. Taslima Khatun, Sazzad Hossain, Sujon Kumar Mondal, Muhammad Ariful Islam, Mithun Sikder, Md. Ripon Hossain, Joydeb Chowdhury, Swapan Kumar Sarker, Kamrun Nahar, Shimul Islam, Bina Khatun, Md. Usuf Ali, and Anik Mitra for their support in dengue diagnostic testing at both sites, and Mohimenul Haque Rolin for his support in uploading the genomes. We gratefully acknowledge the support of the Biotechnology and Biological Sciences Research Council (BBSRC); Nicol Janecko was funded by the BBSRC Institute Strategic Programmes Microbes and Food Safety BB/X011011/1 and BBSRC International Partnering Award BB/X018482/1.

## Notes

### Competing Interest Statement

The authors have declared no competing interest.

### Summary of Updates

No substantive changes have been made to the manuscript. We have made two minor corrections to improve formatting and readability: 1. In the submission portal, the headings of the structured abstract (Background, Methods, Results, and Conclusion) have been bolded. 2. In the Methods section, we edited a typographical error in a subheading and restored the paragraph break. These corrections do not affect the scientific content, analyses, results, or conclusions of the manuscript.

