## Supplementary information for "Dengue serotype shifts and lineage dynamics at two hospitals in Bangladesh, 2019-2025: a retrospective genomic study"

***Nath et al***

### Text S1. Evaluation of serotyping with extracted RNA and direct serum

Across all years, 577 samples were tested after RNA extraction and 1384 directly from serum. Direct testing began in 2021 and accounted for all tests in 2024 and 2025 (table S2). We restricted adjusted comparisons to 2021–23, when both methods were used.

Among successfully typed samples, the median cycle threshold was 28·19 (IQR 25·29–30·55) with direct testing and 22·43 (IQR 19·18–26·06) after extraction. Overall, 313 of 1384 (22·6%) and 29 of 577 (5·0%) samples, respectively, could not be typed. The odds of non-detection were higher with direct testing after adjustment for hospital and year (adjusted odds ratio 9·53, 95% CI 5·34–17·01, $p<0·001$).

Among 896 samples typed as DENV2 or DENV3 in 2021–23, the adjusted odds ratio for detecting DENV3 versus DENV2 with direct testing was 1·03 (95% CI 0·46–2·31, $p=0·94$), controlling for hospital, year, and calendar month. In 2023, extraction was more common early in the season and the adjusted odds of identifying DENV3 decreased by calendar month (aOR per month 0·56, 95% CI 0·43–0·72, $p<0·001$), coinciding with a decline in the proportion of DENV3 as the dengue season progressed.

### Text S2. Additional methods and envelope protein variation

#### DENV serotyping

DENV serotyping was performed using reverse transcription quantitative PCR (RT-qPCR), either following RNA extraction or directly from serum. For extraction-based serotyping, RNA was extracted from 200 µL of serum using the QIAamp Viral RNA Mini Kit (cat. no. 52906, Qiagen, USA), Quick-RNA Viral Kit (cat. no. R1035, Zymo Research, USA), or Quick-DNA/RNA Viral MagBead Kit (cat. no. R2140, Zymo Research, USA), according to the manufacturers’ instructions.

Serotyping was performed using qScript XLT 1-Step RT-qPCR ToughMix Low-ROX (cat. no. 95134-500, Quantabio, USA) with previously published serotype-specific primers and probes[1] (table S1). Final primer concentrations were 1 µM for DENV1 and DENV3 and 500 nM for DENV2 and DENV4; all probes were used at 900 nM. Each 25 µL reaction contained 5 µL of extracted RNA. Thermocycling conditions comprised reverse transcription at 50 °C for 30 min, initial denaturation at 95 °C for 2 min, followed by 40 cycles of 95 °C for 10 s and 60 °C for 1 min. Samples were considered positive for a serotype when a sigmoidal amplification curve was observed with a Ct value $\leq 37$.

For direct serum serotyping, the same RT-qPCR conditions were used, substituting 2 µL of serum for 5 µL of extracted RNA. The yearly numbers of samples processed using each method are summarized in table S2.

#### Amplicon-based whole-genome sequencing

Viral RNA was extracted using the RNA extraction methods described above. Amplicon-based library preparation followed the published DengueSeq protocol[2] using the Illumina COVIDSeq Test Kit (research-use-only version; cat. no. 20043675, Illumina, USA) and the corresponding pan-serotype primer pools. The reverse transcription step was extended from 10 to 30 min at 50 °C to increase cDNA yield. Prepared libraries were sequenced on Illumina iSeq 100 or NextSeq 2000 platforms using 150 bp paired-end sequencing.

#### Metagenomic sequencing to develop of a DENV3-spec amplicon primer scheme

Initial amplicon sequencing of DENV3 samples revealed reproducible gaps in genome coverage. To obtain reference sequences for primer redesign, four DENV3 serum samples underwent unbiased RNA metagenomic sequencing. Serum was diluted to a final volume of 1 mL with sterile phosphate-buffered saline and passed through 0.45 µm Minisart High Flow syringe filters (cat. no. ST16555-K, Sartorius, Germany). RNA was extracted from 200 µL of filtrate using the Quick-DNA/RNA Microprep Plus Kit (cat. no. D7005, Zymo Research, USA). The extraction protocol was modified by applying RNase-Free DNase (cat. no. 79254, Qiagen, Germany) to the extraction column after lysate filtration, followed by incubation at room temperature for 10 min. Subsequent steps followed the manufacturer’s protocol. Sequencing libraries were prepared using the NEBNext Ultra II RNA Library Prep Kit for Illumina (cat. no. E7770L, New England Biolabs, USA), following a previously published protocol.[3]

Metagenomic consensus sequences were used to design a DENV3-specific amplicon scheme using PrimalScheme v3.3.0.[4] The scheme comprised 28 primer pairs spanning the DENV3 genome (table S4). Primer pairs were validated using the SuperScript III One-Step RT-PCR System with Platinum Taq DNA Polymerase (cat. no. 12574026, Thermo Fisher Scientific, USA), with 5 µL of DENV3 RNA and primers at a final concentration of 400 nM. Amplification conditions were 55 °C for 30 min, 94 °C for 2 min, followed by 35 cycles of 94 °C for 10 s and 63 °C for 1 min. PCR products were mixed with an equal volume of 2× BlueJuice Gel Loading Buffer (cat. no. 10816015, Thermo Fisher Scientific, USA) and analysed by electrophoresis on 2% agarose gels containing SYBR Safe DNA Gel Stain (cat. no. S33102, Thermo Fisher Scientific, USA), using 1 kb Plus or 100 bp DNA ladders as appropriate. Electrophoresis was performed at 100 V for 60 min.

Primer optimisation was performed in two stages. Initially, six newly designed primer pairs (DENV3_5 to DENV3_10) were incorporated into the published DengueSeq scheme (figure S1B). Primer pairs 5, 7 and 9 were combined into one supplementary pool, while pairs 6, 8 and 10 formed a second pool. Each supplementary pool was prepared at 10 µM, and 1 µL was added to the corresponding DengueSeq primer pool-sample mixture.

Following identification of additional coverage gaps, the remaining 22 primer pairs were validated (figure S2B), and the complete DENV3-specific scheme was implemented. The 28 primer pairs were divided into two pools containing 14 pairs each, with odd-numbered pairs assigned to pool 1 and even-numbered pairs to pool 2. The final primer pool concentration was 8.23 µM. Amplicon library preparation and sequencing followed the methods described above. The performance of the initial, combined and final primer schemes is described in the main Results.

#### Genome assembly

Consensus genomes from amplicon sequencing were generated using the CZ ID consensus genome pipeline v3.5.0, an open-source cloud-based platform for next-generation sequencing analysis.[5] Reference sequences used for consensus generation were MF033243.1 for DENV1, PP709301.1 for DENV2, MN018388.1 for DENV3, and NC_002640.1 for DENV4. Metagenomic sequencing data were analysed using the CZ ID metagenomics pipeline v8.3.15.[5] Consensus genomes are available under ENA study accession PRJEB132710 (tables S3 and S6).

#### Phylogenetic analysis

Publicly available DENV genomes and associated metadata were downloaded from Nextstrain on 21 June 2026.[6] Genomes required at least 90% coverage and metadata on country, collection year, genotype, and host. The comparison included 7510 DENV1, 6586 DENV2, 3257 DENV3, and 1459 DENV4 genomes. We annotated trees by sampling location.

BEAST analyses employed a general time-reversible substitution model with gamma-distributed among-site rate variation (GTR+G4+I) and an uncorrelated lognormal relaxed molecular clock. A Skygrid coalescent prior was used (default grid points and time boundaries). Year of sample collection was used for tip-date calibration. Markov chain Monte Carlo (MCMC) analyses were run for 500 million states, sampling every 10,000 states, with the initial 10% discarded as burn-in.

Convergence and effective sample sizes were evaluated using Tracer v1.7.1, with effective sample sizes (ESS) greater than 200 considered acceptable. Maximum clade credibility (MCC) trees were generated using TreeAnnotator and visualised using iTOL v6.[7] No formal ancestral geographic state reconstruction was performed.

#### Envelope protein analysis

Envelope (E) protein analysis for amino acid variation assessment included 39 DENV2 lineage 2II_F.1.1 genomes and 101 DENV3 lineage 3I_A.2 genomes, combining newly generated sequences with publicly available Bangladeshi genomes. Genomes were selected from the Nextstrain clades of respective DENV2 and DENV3 lineages. Residue-level Shannon entropy was assessed using Nextclade,[6] with the reference sequences hDenV2/Thailand/CDC-16681/1964 for DENV2 and hDenV3/Sri Lanka/IMTSSA-1266/2000 for DENV3. DENV3 sequence alignments ordered by sample collection year were visualised using ESPripts.[8]

Shannon entropy describes the distribution of amino acids at one position across aligned genomes. An invariant position has zero entropy. Two amino acids present in similar proportions yield greater entropy than a common amino acid and a rare alternative. This analysis pools collection years and does not estimate the rate of change. The most variable positions were 223 for DENV3 and 432 for DENV2 (figures S8 and S9).

E-protein comparison with vaccine strains included 15 DENV1 (lineages 1III_A and 1I_K.1.1), 39 DENV2 (2II_F.1.1), 101 DENV3 (3I_A.2) and four DENV4 (4II_A.1) Bangladeshi genomes, including the ones generated in this study. Genome selection criteria were similar to E-protein variation analysis. Reference sequences used for TV005 comparisons were AY145123.1 (DENV1), M29095.1 (DENV2), AY656170.1 (DENV3) and AY376438.1 (DENV4). References used for TAK-003 comparisons were AF180817.1 (DENV1), M84728.1 (DENV2), AF317645.1 (DENV3) and U18429.1 (DENV4). Amino acid sequences were aligned using MAFFT v7.526.[9] E-protein domain boundaries were obtained from published structural studies (table S10). Amino acid substitutions relative to vaccine reference sequences were identified and their frequencies calculated for each serotype and lineage.

Substitution patterns were visualised using Python v3.10.12 with Matplotlib and NumPy in JupyterLab v4.0.7.

Three-dimensional E-protein structures were generated using AlphaFold 3.[10] Residues showing elevated sequence diversity were mapped onto the predicted structures using PyMOL v3.1, while substitutions relative to vaccine reference sequences were visualized using UCSF ChimeraX v1.12.[11]

#### Statistical analysis

To measure the effect in the outcome of transition from extraction-based to direct-serum RT-qPCR, we conducted two exploratory analyses restricted to 2021–23, when both methods were utilised. The first logistic regression was to compare the odds of unsuccessful serotyping between the two methods, adjusting for hospital and year of collection. Second, among samples successfully typed as DENV2 or DENV3, we compared the odds of identifying DENV3 between methods, additionally adjusting for calendar month (text S1).

**Table S1. Published primers and probes for dengue virus serotyping**

| Target | Primer/Probe | Sequence (5’-3’) | 5'-end (Dye) | 3'-end |
|---|---|---|---|---|
| DENV1 | DENV1-F | CAAAAGGAAGTCGYGCAATA | -- | -- |
| | DENV1-R | CTGAGTGAATTCTCTCTGCTRAAC | -- | -- |
| | DENV1-Pb | CATGTGGYTGGGAGCRCGC | FAM | BHQ1 |
| DENV2 | DENV2-F | CAGGCTATGGCACYGTCACGAT | -- | -- |
| | DENV2-R | CCATYTGCAGCARCACCATCTC | -- | -- |
| | DENV2-Pb | CTCYCCRAGAACGGGCCTCGACTTCAA | HEX | BHQ1 |
| DENV3 | DENV3-F | GGACTRGACACACGCACCCA | -- | -- |
| | DENV3-R | CATGTCTCTACCTTCTCGACTTGYCT | -- | -- |
| | DENV3-Pb | ACCTGGATGTCGGCTGAAGGAGCTTG | TEXAS RED | BHQ2 |
| DENV4 | DENV4-F | TTGTCCTAATGATGCTRGTCG | -- | -- |
| | DENV4-R | TCCACCYGAGACTCCTTCCA | -- | -- |
| | DENV4-Pb | TYCCTACYCCTACGCATCGCATTCCG | CY5 | BHQ3 |

**Table S2. Serotyping attempts and outcomes by year and method**

| Year | RNA extraction, n | Direct serum, n | Total attempted, n | Serotype assigned, n (%) | Serotype not detected, n (%) |
| --- | --- | --- | --- | --- | --- |
| 2019 | 275 | 0 | 275 | 262 (95.3) | 13 (4.7) |
| 2020 | 19 | 0 | 19 | 19 (100.0) | 0 (0.0) |
| 2021 | 81 | 264 | 345 | 278 (80.6) | 67 (19.4) |
| 2022 | 145 | 134 | 279 | 208 (74.6) | 71 (25.4) |
| 2023 | 57 | 483 | 540 | 415 (76.9) | 125 (23.1) |
| 2024 | 0 | 203 | 203 | 173 (85.2) | 30 (14.8) |
| 2025 | 0 | 300 | 300 | 264 (88.0) | 36 (12.0) |
| Total | 577 | 1384 | 1961 | 1619 (82.6) | 342 (17.4) |

**Table S3. Quality metrics for four metagenomic DENV3 genomes**

| Sample name | Accession ID | Total reads | Passed filters reads | Passed filters reads (%) | Aligned contigs | Coverage depth (x) | Coverage breadth (%) |
| --- | --- | --- | --- | --- | --- | --- | --- |
| DENV_S3_016 | ERS33237133 | 14751764 | 32640 | 0.221 | 1 | 185 | 99.7 |
| DENV_S3_017 | ERS33237134 | 20090414 | 1810322 | 9.011 | 2 | 2042 | 99.7 |
| DENV_S3_018 | ERS33237135 | 13292738 | 192138 | 1.445 | 1 | 254.5 | 99.6 |
| DENV_S3_019 | ERS33237136 | 10820154 | 47474 | 0.439 | 3 | 41.7 | 98.8 |

### Figure S1. DENV3 sequencing optimization with combination of DengueSeq and in-house primers

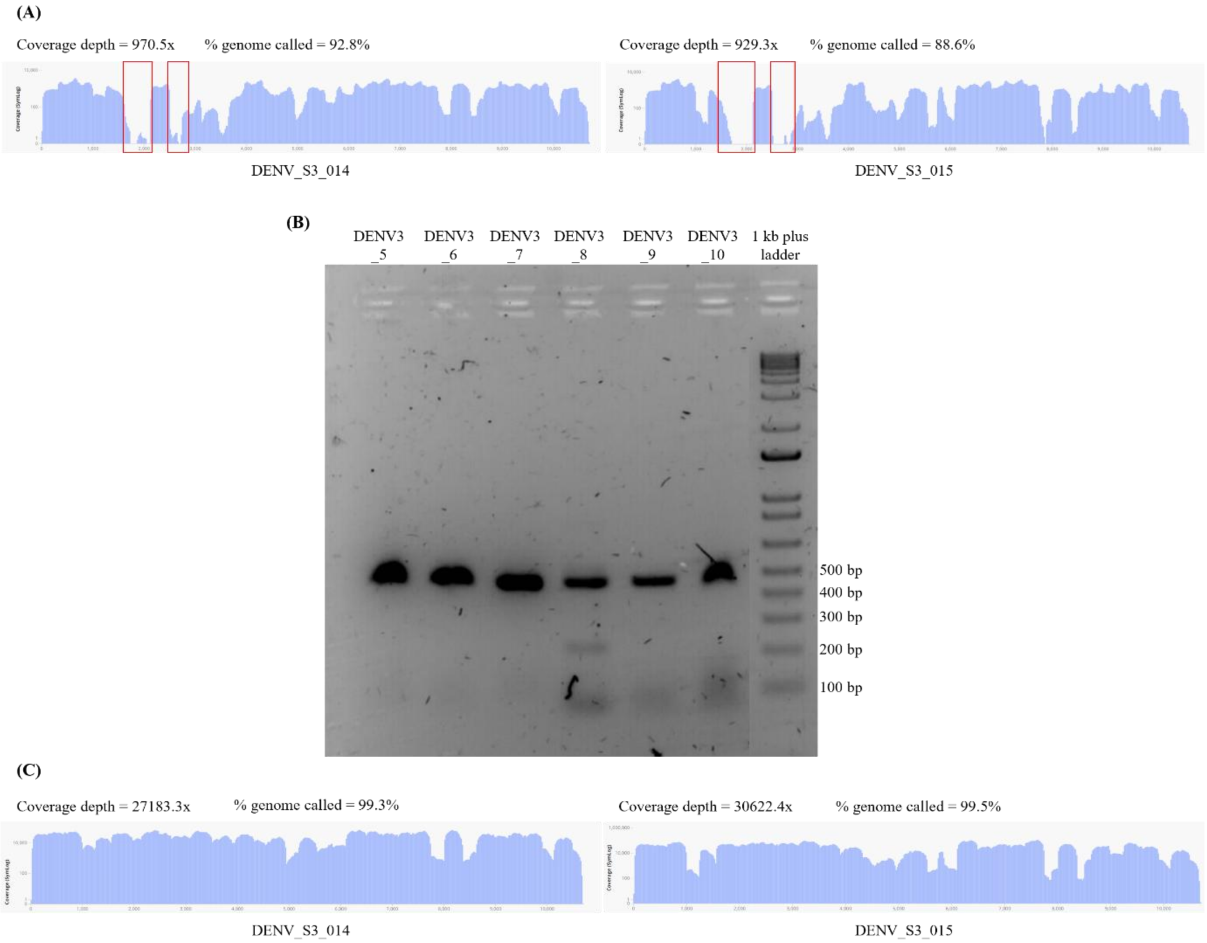

**Figure S1. DENV3 sequencing optimization with combination of DengueSeq and in-house primers. (A)** Gap regions in DENV3 amplicon-based whole genome sequences. Gaps were noticed approximately in the 1600-2120 and 2450-2750 nucleotide regions (marked with red boxes). **(B)** Primer validation gel electrophoresis result for 6 primer sets (DENV3_5 to DENV3_10 from Table S4). 1 kb plus ladder was used in this gel. **(C)** Gap-filled sequences generated using a combination of DengueSeq primers and 6 sets of CHRF-designed primers (DENV3_5 to DENV3_10 from Table S4).

**Table S4. DENV3 whole-genome sequencing primers developed at CHRF**

| Name | Primer Sequence 5' to 3' | Pool | Primer Length |
| --- | --- | --- | --- |
| DENV3_1_Left | AGAACAGTTTCGACTCGGAAGCT | 1 | 23 |
| DENV3_1_Right | TTCTTCCCCACAATCATGCGC | 1 | 21 |
| DENV3_2_Left | ACTTGCTTTCCACTTGACTTCACG | 2 | 24 |
| DENV3_2_Right | ACTTTCTGGGTCAAGGAAGTGCC | 2 | 23 |
| DENV3_3_Left | ATCGAGAAGGTAGAGACATGGGC | 1 | 23 |
| DENV3_3_Right | CCTCTGTCCACGTATGTGTGCT | 1 | 22 |
| DENV3_4_Left | ACAACTGACTCAAGGTGCCCT | 2 | 21 |
| DENV3_4_Right | AGCCCCTGATGTCCATGGTAGA | 2 | 22 |
| DENV3_5_Left | AAAGCATGGATGGTGCATAGACAAT | 1 | 25 |
| DENV3_5_Right | CCACTGGGTTAGCTGTGATCAGT | 1 | 23 |
| DENV3_6_Left | AGACGCACCTTGCAAGATTCCA | 2 | 22 |
| DENV3_6_Right | TGATGATTCCTATCACAATGCATGAAAATG | 2 | 30 |
| DENV3_7_Left | CTCCTGGATAATGAAAATTGGAATAGGTGT | 1 | 30 |
| DENV3_7_Right | CTCCATGGGTTGTGGTGTTAGTG | 1 | 23 |
| DENV3_8_Left | AAATTAACGGTAGTTGTGGGTGACATAA | 2 | 28 |
| DENV3_8_Right | TCTCTAACACACCATTGCTCCAGA | 2 | 24 |
| DENV3_9_Left | AGGTAAAAACCTGCACATGGCC | 1 | 22 |
| DENV3_9_Right | CTCTTCGAAGAGGATTGCAAGACAC | 1 | 25 |
| DENV3_10_Left | GCAGGGAGTGGAAAGGTGGATA | 2 | 22 |
| DENV3_10_Right | ACCAATGCCGTCCATAGTTGGT | 2 | 22 |
| DENV3_11_Left | CCTTGGGGCTCATGGCTCTTAA | 1 | 22 |
| DENV3_11_Right | TCCCATGTCACATCTGCTGCT | 1 | 21 |
| DENV3_12_Left | AGCGTGCTACGTTATAACTGGCA | 2 | 23 |
| DENV3_12_Right | CCATTGTATGTTAACACTGCTCCTCTT | 2 | 27 |
| DENV3_13_Left | TGGAGTGCAAAAAGAAGGAGTTTTCC | 1 | 26 |
| DENV3_13_Right | TGGAGATCCATTATGGTTAGATTTCGTTTTT | 1 | 31 |
| DENV3_14_Left | AACAAACGCAGAACCAGACGG | 2 | 21 |

| Name | Primer Sequence 5' to 3' | Pool | Primer Length |
| --- | --- | --- | --- |
| DENV3_14_Right | AGGTGTGGCCGTCATGAAGAT | 2 | 21 |
| DENV3_15_Left | CCATTTCACAGACCCAGCCAGT | 1 | 22 |
| DENV3_15_Right | GGGTCCGTCCGTCAAAATGACT | 1 | 22 |
| DENV3_16_Left | CAGATAGAGTGATCGACCCAAGAAGA | 2 | 26 |
| DENV3_16_Right | CTCTAAAATTTGATTGTTGCGCTCTCC | 2 | 27 |
| DENV3_17_Left | GCCCATAAAGTAGCATCAGAAGGAATC | 1 | 27 |
| DENV3_17_Right | CCCTTTGCCTGATATCAAGAAAAGCA | 1 | 26 |
| DENV3_18_Left | ACACTCTTACTCCTGGGACTCATG | 2 | 24 |
| DENV3_18_Right | TGGAATTCTCTATGGTATGTCTCAACATTG | 2 | 30 |
| DENV3_19_Left | GCATCAGCCTGGACATTGTACG | 1 | 22 |
| DENV3_19_Right | AAAATGCCCATGATGTTCTCATTAACAAA | 1 | 29 |
| DENV3_20_Left | AACTAGGACAAGTTATGCTCCTGGT | 2 | 25 |
| DENV3_20_Right | CAGGAATGACCATGTTTCTCTCCAC | 2 | 25 |
| DENV3_21_Left | ATCCAGAGGCAGCGCAAAAC | 1 | 20 |
| DENV3_21_Right | TGAGAGTGGATTTCTCACAAGCATTC | 1 | 26 |
| DENV3_22_Left | GATTGAGCACCTAGAAAGACTACAAAGG | 2 | 28 |
| DENV3_22_Right | GTCATTGCCATCTGTGTCACCG | 2 | 22 |
| DENV3_23_Left | AACTCCTCACGAAACCATGGGA | 1 | 22 |
| DENV3_23_Right | CCCAACCACATGTACCATATGGCT | 1 | 24 |
| DENV3_24_Left | GGCAAGAGAGAGAAGAAACTTGGAG | 2 | 25 |
| DENV3_24_Right | TTCAGACCATAAGTTCCCACCTGT | 2 | 24 |
| DENV3_25_Left | AGGGTACGGTAATGGACATTATATCTAGG | 1 | 29 |
| DENV3_25_Right | TCTCGCTCTCCCTATCAATTCATCC | 1 | 25 |
| DENV3_26_Left | AGATGGAAGAAAGTTGGTAGTCCCC | 2 | 25 |
| DENV3_26_Right | CCTATGAGGCTTCTTACCTGTTGAATTG | 2 | 28 |
| DENV3_27_Left | TCCATATCTAGGGAAGAGAGAGGACC | 1 | 26 |
| DENV3_27_Right | TGCTGCGTTGTGTCATGGGA | 1 | 20 |
| DENV3_28_Left | CAATGAAGAGTTTCTAGACTACATGCCTT | 2 | 29 |
| DENV3_28_Right | CTGGTCTCTCCCAGCGTCAATA | 2 | 22 |

### Figure S2. DENV3 sequencing optimization with only in-house primer set.

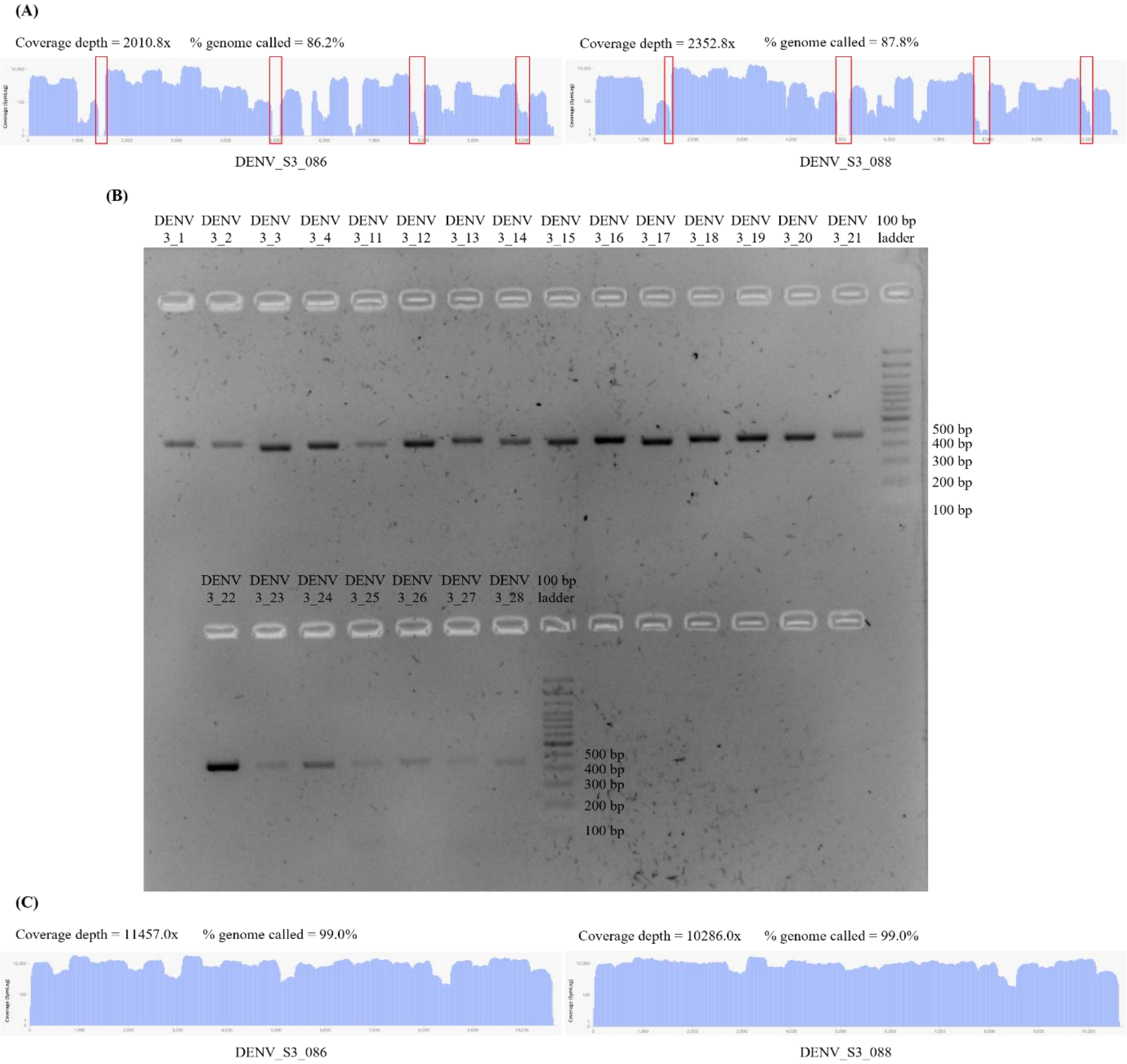

**Figure S2. DENV3 sequencing optimization with only in-house primer set. (A)** Gap regions in DENV3 amplicon-based whole genome sequences after using combination of DengueSeq and CHRF primers. Gaps were noticed approximately in the 1450-1550, 4900-5200, 7700-8000, and 9850-10,150 nucleotide regions (marked with red boxes). **(B)** Primer validation gel electrophoresis result for 22 primer sets (DENV3_1-DENV3_4 and DENV3_11-DENV3_28 from Table S4). 100 bp ladder was used in this gel. **(C)** Consensus genome of DENV3 sequences generated with full set of primers designed by CHRF. This figure shows successful generation of consensus genome with high genome coverage using CHRF primers.

**Table S5. Genomes retained by serotype, year, and hospital**

| Serotype | Site | 2019 | 2020 | 2021 | 2022 | 2023 | 2024 | 2025 | Total |
|---|---|---|---|---|---|---|---|---|---|
| DENV1 | BSHI | 3 | 0 | 0 | 0 | 0 | 0 | 1 | 10 |
| | KWMCH | 6 | 0 | 0 | 0 | 0 | 0 | 0 | |
| DENV2 | BSHI | 8 | 0 | 1 | 0 | 5 | 7 | 4 | 40 |
| | KWMCH | 2 | 0 | 1 | 0 | 4 | 3 | 5 | |
| DENV3 | BSHI | 9 | 8 | 8 | 6 | 8 | 8 | 8 | 69 |
| | KWMCH | 1 | 0 | 2 | 2 | 5 | 2 | 2 | |
| DENV4 | BSHI | 0 | 0 | 0 | 0 | 1 | 1 | 1 | 3 |
| | KWMCH | 0 | 0 | 0 | 0 | 0 | 0 | 0 | |

**Table S6. Quality metrics for 118 genomes obtained by amplicon sequencing**

| Sample name | Accession ID | Reference accession ID | % genome called / genome coverage | Coverage depth (x) |
| --- | --- | --- | --- | --- |
| **DENV1** | | | | |
| DENV_S1_020 | ERS33237079 | MF033243.1 | 97.9 | 14217.9 |
| DENV_S1_021 | ERS33237080 | MF033243.1 | 97.2 | 9949.7 |
| DENV_S1_023 | ERS33237081 | MF033243.1 | 92.6 | 6307.4 |
| DENV_S1_024 | ERS33237082 | MF033243.1 | 96.1 | 7758.2 |
| DENV_S1_035 | ERS33237083 | MF033243.1 | 98.4 | 8450.7 |
| DENV_S1_037 | ERS33237084 | MF033243.1 | 92.1 | 7326.6 |
| DENV_S1_038 | ERS33237085 | MF033243.1 | 97.6 | 7664.4 |
| DENV_S1_039 | ERS33237086 | MF033243.1 | 91.2 | 8132.6 |
| DENV_S1_040 | ERS33237087 | MF033243.1 | 98.5 | 9767.3 |
| DENV_S1_115 | ERS33237088 | MF033243.1 | 96.7 | 3764.4 |
| **DENV2** | | | | |
| DENV_S2_007 | ERS33237089 | PP709301.1 | 99.1 | 6022.5 |
| DENV_S2_013 | ERS33237090 | PP709301.1 | 94.8 | 1172.4 |
| DENV_S2_025 | ERS33237091 | PP709301.1 | 99.1 | 8845.1 |
| DENV_S2_026 | ERS33237092 | PP709301.1 | 99.1 | 6805 |
| DENV_S2_027 | ERS33237093 | PP709301.1 | 99.1 | 6558.5 |
| DENV_S2_028 | ERS33237094 | PP709301.1 | 99.1 | 9612.3 |
| DENV_S2_029 | ERS33237095 | PP709301.1 | 98.6 | 7972.6 |
| DENV_S2_030 | ERS33237096 | PP709301.1 | 99.1 | 7533.7 |
| DENV_S2_031 | ERS33237097 | PP709301.1 | 99.1 | 7223.4 |
| DENV_S2_032 | ERS33237098 | PP709301.1 | 90.9 | 3201.9 |
| DENV_S2_033 | ERS33237099 | PP709301.1 | 99.1 | 8053.8 |
| DENV_S2_034 | ERS33237100 | PP709301.1 | 97.3 | 9716.2 |
| DENV_S2_041 | ERS33237101 | PP709301.1 | 97.3 | 6782 |
| DENV_S2_042 | ERS33237102 | PP709301.1 | 90.4 | 4556.9 |
| DENV_S2_043 | ERS33237103 | PP709301.1 | 99.1 | 7380.9 |
| DENV_S2_044 | ERS33237104 | PP709301.1 | 96.3 | 4975.3 |

| | | | | |
|---|---|---|---|---|
| DENV_S2_045 | ERS33237105 | PP709301.1 | 97.4 | 8360 |
| DENV_S2_090 | ERS33237106 | PP709301.1 | 99.1 | 12464.8 |
| DENV_S2_091 | ERS33237107 | PP709301.1 | 99.1 | 13464.7 |
| DENV_S2_092 | ERS33237108 | PP709301.1 | 99.7 | 12200.2 |
| DENV_S2_093 | ERS33237109 | PP709301.1 | 99.1 | 10970.6 |
| DENV_S2_094 | ERS33237110 | PP709301.1 | 99.1 | 13416.2 |
| DENV_S2_095 | ERS33237111 | PP709301.1 | 99.1 | 12069.1 |
| DENV_S2_096 | ERS33237112 | PP709301.1 | 99.2 | 9231.5 |
| DENV_S2_097 | ERS33237113 | PP709301.1 | 99.5 | 14593.3 |
| DENV_S2_098 | ERS33237114 | PP709301.1 | 99.4 | 63092.5 |
| DENV_S2_099 | ERS33237115 | PP709301.1 | 93 | 32573.4 |
| DENV_S2_107 | ERS33237116 | PP709301.1 | 99.2 | 54332.5 |
| DENV_S2_110 | ERS33237117 | PP709301.1 | 99.1 | 46509.4 |
| DENV_S2_111 | ERS33237118 | PP709301.1 | 99.2 | 49715.8 |
| DENV_S2_112 | ERS33237119 | PP709301.1 | 99.2 | 60566.6 |
| DENV_S2_116 | ERS33237120 | PP709301.1 | 99.1 | 9167 |
| DENV_S2_117 | ERS33237121 | PP709301.1 | 99.1 | 10217.7 |
| DENV_S2_118 | ERS33237122 | PP709301.1 | 99.2 | 16768.3 |
| DENV_S2_119 | ERS33237123 | PP709301.1 | 99.1 | 10558.6 |
| DENV_S2_120 | ERS33237124 | PP709301.1 | 99.1 | 10757.5 |
| DENV_S2_121 | ERS33237125 | PP709301.1 | 99.1 | 5875.4 |
| DENV_S2_122 | ERS33237126 | PP709301.1 | 99.1 | 15006.1 |
| DENV_S2_123 | ERS33237127 | PP709301.1 | 99.2 | 16154.9 |
| DENV_S2_124 | ERS33237128 | PP709301.1 | 99.2 | 16954.9 |
| **DENV3** | | | | |
| DENV_S3_009 | ERS33237129 | MN018388.1 | 98.3 | 6326.6 |
| DENV_S3_010 | ERS33237130 | MN018388.1 | 99 | 8799.9 |
| DENV_S3_014 | ERS33237131 | MN018388.1 | 99.3 | 27183.3 |
| DENV_S3_015 | ERS33237132 | MN018388.1 | 99.5 | 30622.4 |
| DENV_S3_047 | ERS33237137 | MN018388.1 | 98 | 2199.7 |
| DENV_S3_048 | ERS33237138 | MN018388.1 | 96.5 | 1453.4 |
| DENV_S3_049 | ERS33237139 | MN018388.1 | 98.3 | 1932.9 |

| | | | | |
|---|---|---|---|---|
| DENV_S3_050 | ERS33237140 | MN018388.1 | 94.4 | 3636.1 |
| DENV_S3_051 | ERS33237141 | MN018388.1 | 98 | 1841.2 |
| DENV_S3_052 | ERS33237142 | MN018388.1 | 98.6 | 2091.2 |
| DENV_S3_053 | ERS33237143 | MN018388.1 | 98.5 | 1924.6 |
| DENV_S3_055 | ERS33237144 | MN018388.1 | 95.6 | 1869.5 |
| DENV_S3_056 | ERS33237145 | MN018388.1 | 99.2 | 1982.5 |
| DENV_S3_057 | ERS33237146 | MN018388.1 | 99.1 | 2067.1 |
| DENV_S3_058 | ERS33237147 | MN018388.1 | 98.6 | 1579.9 |
| DENV_S3_059 | ERS33237148 | MN018388.1 | 99 | 1855.7 |
| DENV_S3_060 | ERS33237149 | MN018388.1 | 99 | 2404.4 |
| DENV_S3_061 | ERS33237150 | MN018388.1 | 96.5 | 2076.6 |
| DENV_S3_062 | ERS33237151 | MN018388.1 | 97.6 | 1911.3 |
| DENV_S3_063 | ERS33237152 | MN018388.1 | 98.9 | 2138.4 |
| DENV_S3_064 | ERS33237153 | MN018388.1 | 93.4 | 1854.8 |
| DENV_S3_065 | ERS33237154 | MN018388.1 | 97.2 | 1740.3 |
| DENV_S3_066 | ERS33237155 | MN018388.1 | 95.6 | 1923.5 |
| DENV_S3_067 | ERS33237156 | MN018388.1 | 91.7 | 1782.6 |
| DENV_S3_068 | ERS33237157 | MN018388.1 | 93.1 | 1761.3 |
| DENV_S3_069 | ERS33237158 | MN018388.1 | 95.2 | 1622.4 |
| DENV_S3_070 | ERS33237159 | MN018388.1 | 93 | 1510.3 |
| DENV_S3_071 | ERS33237160 | MN018388.1 | 98.8 | 1707.4 |
| DENV_S3_072 | ERS33237161 | MN018388.1 | 97.2 | 1244 |
| DENV_S3_073 | ERS33237162 | MN018388.1 | 95.1 | 3874.4 |
| DENV_S3_074 | ERS33237163 | MN018388.1 | 98.9 | 2268.7 |
| DENV_S3_075 | ERS33237164 | MN018388.1 | 98.1 | 2319.6 |
| DENV_S3_076 | ERS33237165 | MN018388.1 | 99.1 | 2514.1 |
| DENV_S3_077 | ERS33237166 | MN018388.1 | 98.8 | 2002.5 |
| DENV_S3_078 | ERS33237167 | MN018388.1 | 99 | 2298.7 |
| DENV_S3_079 | ERS33237168 | MN018388.1 | 99 | 2524.2 |
| DENV_S3_080 | ERS33237169 | MN018388.1 | 99.3 | 2933.6 |
| DENV_S3_081 | ERS33237170 | MN018388.1 | 98.4 | 2492.7 |
| DENV_S3_082 | ERS33237171 | MN018388.1 | 90.1 | 1177 |

| | | | | |
|---|---|---|---|---|
| DENV_S3_083 | ERS33237172 | MN018388.1 | 95.3 | 2070.5 |
| DENV_S3_084 | ERS33237173 | MN018388.1 | 90.5 | 1575.1 |
| DENV_S3_085 | ERS33237174 | MN018388.1 | 98.9 | 6886 |
| DENV_S3_086 | ERS33237175 | MN018388.1 | 99 | 11457 |
| DENV_S3_087 | ERS33237176 | MN018388.1 | 98.9 | 8344.3 |
| DENV_S3_088 | ERS33237177 | MN018388.1 | 99 | 10286 |
| DENV_S3_089 | ERS33237178 | MN018388.1 | 95.8 | 2564.3 |
| DENV_S3_100 | ERS33237179 | MN018388.1 | 99.4 | 45341.8 |
| DENV_S3_101 | ERS33237180 | MN018388.1 | 99.3 | 43672.1 |
| DENV_S3_102 | ERS33237181 | MN018388.1 | 99.2 | 32632.1 |
| DENV_S3_103 | ERS33237182 | MN018388.1 | 93.8 | 14090.2 |
| DENV_S3_104 | ERS33237183 | MN018388.1 | 99.1 | 35362.2 |
| DENV_S3_105 | ERS33237184 | MN018388.1 | 99.2 | 36157.2 |
| DENV_S3_106 | ERS33237185 | MN018388.1 | 98.7 | 46120.9 |
| DENV_S3_113 | ERS33237186 | MN018388.1 | 98.6 | 17648 |
| DENV_S3_114 | ERS33237187 | MN018388.1 | 99.5 | 43464.7 |
| DENV_S3_126 | ERS33237188 | MN018388.1 | 99.6 | 9430.7 |
| DENV_S3_127 | ERS33237189 | MN018388.1 | 98.9 | 7772 |
| DENV_S3_128 | ERS33237190 | MN018388.1 | 98.9 | 5375.8 |
| DENV_S3_129 | ERS33237191 | MN018388.1 | 99 | 7801.8 |
| DENV_S3_130 | ERS33237192 | MN018388.1 | 98.9 | 9673.1 |
| DENV_S3_131 | ERS33237193 | MN018388.1 | 98.9 | 7729.1 |
| DENV_S3_132 | ERS33237194 | MN018388.1 | 98.9 | 10380.4 |
| DENV_S3_133 | ERS33237195 | MN018388.1 | 98.9 | 8880.1 |
| DENV_S3_134 | ERS33237196 | MN018388.1 | 95.5 | 7957.9 |
| DENV_S3_135 | ERS33237197 | MN018388.1 | 98.9 | 8541.8 |
| **DENV4** | | | | |
| DENV_S4_022 | ERS33237198 | NC_002640.1 | 99.2 | 10071.4 |
| DENV_S4_046 | ERS33237199 | NC_002640.1 | 99 | 4442.1 |
| DENV_S4_125 | ERS33237200 | NC_002640.1 | 91 | 15152.4 |

**Table S7. Lineage assignments by year of collection**

| Serotype | Lineage | 2019 | 2020 | 2021 | 2022 | 2023 | 2024 | 2025 |
|---|---|---|---|---|---|---|---|---|
| **DENV1** | 1III_A | 9 | | | | | | 1 |
| **DENV2** | 2II_A.2.1 | 1 | | | | | | |
| | 2II_F.1.1.2 | 9 | | 2 | | | | |
| | 2II_F.1.1 | | | | | 9 | 10 | 9 |
| **DENV3** | 3III_B.3.1 | 1 | | | | | | |
| | 3III_B.3 | | | | | | 1 | |
| | 3I_A.2 | 9 | 8 | 10 | 8 | 13 | 9 | 10 |
| **DENV4** | 4II_A.1 | | | | | 1 | 1 | 1 |

**Table S8. Public genomes included in the DENV3 and DENV2 Bayesian analyses**

| Accession | Accession version | Country | Year of collection | Sequence length | Host | Genome coverage | E gene coverage | Lineage |
|---|---|---|---|---|---|---|---|---|
| **DENV3** | | | | | | | | |
| PP711274 | PP711274.1 | Bangladesh | 2019-08-13 | 10707 | Homo sapiens | 100.0% | 100.0% | 3I_A.2 |
| PP968117 | PP968117.1 | Russia | 2024-03-13 | 10707 | Homo sapiens | 100.0% | 100.0% | 3I_A.2 |
| OR821935 | OR821935.1 | USA | 2023-08-28 | 10546 | Homo sapiens | 97.0% | 100.0% | 3I_A.2 |
| OK079104 | OK079104.1 | Bangladesh | 2020-11-24 | 10602 | Homo sapiens | 98.4% | 100.0% | 3I_A.2 |
| ON103303 | ON103303.1 | Bangladesh | 2021-08-XX | 10661 | Homo sapiens | 99.6% | 100.0% | 3I_A.2 |
| ON103391 | ON103391.1 | Bangladesh | 2021-08-XX | 10668 | Homo sapiens | 99.6% | 100.0% | 3I_A.2 |
| ON111446 | ON111446.1 | Bangladesh | 2021-08-XX | 10651 | Homo sapiens | 99.5% | 100.0% | 3I_A.2 |
| ON115022 | ON115022.1 | Bangladesh | 2021-08-XX | 10652 | Homo sapiens | 99.5% | 100.0% | 3I_A.2 |

| Accession | Accession version | Country | Year of collection | Sequence length | Host | Genome coverage | E gene coverage | Lineage |
| --- | --- | --- | --- | --- | --- | --- | --- | --- |
| ON115024 | ON115024.1 | Bangladesh | 2021-08-XX | 10652 | Homo sapiens | 99.5% | 100.0% | 3I_A.2 |
| ON115026 | ON115026.1 | Bangladesh | 2021-08-XX | 10649 | Homo sapiens | 99.5% | 100.0% | 3I_A.2 |
| ON115030 | ON115030.1 | Bangladesh | 2021-08-XX | 10669 | Homo sapiens | 99.6% | 100.0% | 3I_A.2 |
| ON115183 | ON115183.1 | Bangladesh | 2021-08-XX | 10667 | Homo sapiens | 99.6% | 100.0% | 3I_A.2 |
| ON115812 | ON115812.1 | Bangladesh | 2021-08-XX | 10637 | Homo sapiens | 99.3% | 100.0% | 3I_A.2 |
| ON115815 | ON115815.1 | Bangladesh | 2021-08-XX | 10663 | Homo sapiens | 99.6% | 100.0% | 3I_A.2 |
| ON115817 | ON115817.1 | Bangladesh | 2021-08-XX | 10354 | Homo sapiens | 96.7% | 100.0% | 3I_A.2 |
| ON115819 | ON115819.1 | Bangladesh | 2021-08-XX | 10650 | Homo sapiens | 99.5% | 100.0% | 3I_A.2 |
| ON116130 | ON116130.1 | Bangladesh | 2021-08-XX | 10348 | Homo sapiens | 96.6% | 100.0% | 3I_A.2 |

| Accession | Accession version | Country | Year of collection | Sequence length | Host | Genome coverage | E gene coverage | Lineage |
|---|---|---|---|---|---|---|---|---|
| ON127419 | ON127419.1 | Bangladesh | 2021-08-XX | 10655 | Homo sapiens | 99.5% | 100.0% | 3I_A.2 |
| ON127534 | ON127534.1 | Bangladesh | 2021-08-XX | 10654 | Homo sapiens | 99.5% | 100.0% | 3I_A.2 |
| ON127538 | ON127538.1 | Bangladesh | 2021-08-XX | 10642 | Homo sapiens | 99.4% | 100.0% | 3I_A.2 |
| ON127551 | ON127551.1 | Bangladesh | 2021-08-XX | 10649 | Homo sapiens | 99.5% | 100.0% | 3I_A.2 |
| ON127553 | ON127553.1 | Bangladesh | 2021-08-XX | 10465 | Homo sapiens | 97.7% | 100.0% | 3I_A.2 |
| ON907583 | ON907583.1 | Bangladesh | 2019-06-07 | 10606 | Homo sapiens | 99.1% | 100.0% | 3I_A.2 |
| ON908231 | ON908231.1 | Bangladesh | 2019-06-10 | 10641 | Homo sapiens | 99.4% | 100.0% | 3I_A.2 |
| ON908235 | ON908235.1 | Bangladesh | 2019-06-07 | 10641 | Homo sapiens | 99.4% | 100.0% | 3I_A.2 |
| OP740753 | OP740753.1 | Bangladesh | 2021-10-XX | 10645 | Homo sapiens | 99.4% | 100.0% | 3I_A.2 |

| Accession | Accession version | Country | Year of collection | Sequence length | Host | Genome coverage | E gene coverage | Lineage |
| --- | --- | --- | --- | --- | --- | --- | --- | --- |
| OP741243 | OP741243.1 | Bangladesh | 2021-10-XX | 10602 | Homo sapiens | 98.4% | 100.0% | 3I_A.2 |
| OP741244 | OP741244.1 | Bangladesh | 2021-10-XX | 10610 | Homo sapiens | 98.6% | 100.0% | 3I_A.2 |
| MW396462 | MW396462.1 | Bangladesh | 2019-07-01 | 10400 | Homo sapiens | 97.1% | 100.0% | 3I_A.2 |
| MW396463 | MW396463.1 | Bangladesh | 2019-07-02 | 10444 | Homo sapiens | 97.5% | 100.0% | 3I_A.2 |
| MW396464 | MW396464.1 | Bangladesh | 2019-07-03 | 10680 | Homo sapiens | 99.7% | 99.8% | 3I_A.2 |
| MW396465 | MW396465.1 | Bangladesh | 2019-07-04 | 10707 | Homo sapiens | 100.0% | 100.0% | 3I_A.2 |
| MW396466 | MW396466.1 | Bangladesh | 2019-07-05 | 10702 | Homo sapiens | 99.9% | 100.0% | 3I_A.2 |
| MW396467 | MW396467.1 | Bangladesh | 2019-07-06 | 10444 | Homo sapiens | 97.5% | 100.0% | 3I_A.2 |
| MW396468 | MW396468.1 | Bangladesh | 2019-07-07 | 10707 | Homo sapiens | 100.0% | 100.0% | 3I_A.2 |

| Accession | Accession version | Country | Year of collection | Sequence length | Host | Genome coverage | E gene coverage | Lineage |
|---|---|---|---|---|---|---|---|---|
| MW396469 | MW396469.1 | Bangladesh | 2019-08-01 | 10668 | Homo sapiens | 99.6% | 99.8% | 3I_A.2 |
| MN018377 | MN018377.1 | China | 2015-12-22 | 10708 | Homo sapiens | 100.0% | 99.0% | 3I_A.2 |
| MN018388 | MN018388.1 | China | 2017-11-07 | 10708 | Homo sapiens | 100.0% | 100.0% | 3I_A.2 |
| MN922033 | MN922033.1 | China | 2019-06-10 | 10656 | Homo sapiens | 99.5% | 100.0% | 3I_A.2 |
| MN922034 | MN922034.1 | China | 2019-06-07 | 10606 | Homo sapiens | 99.1% | 100.0% | 3I_A.2 |
| MN922035 | MN922035.1 | China | 2019-06-23 | 10654 | Homo sapiens | 99.5% | 100.0% | 3I_A.2 |
| LC436676 | LC436676.1 | Bangladesh | 2017-10-XX | 10666 | Homo sapiens | 99.6% | 100.0% | 3I_A.2 |
| LC436677 | LC436677.1 | Bangladesh | 2017-10-XX | 10666 | Homo sapiens | 99.6% | 100.0% | 3I_A.2 |
| **DENV2** | | | | | | | | |
| PV571630 | PV571630.1 | China | 2024-10-11 | 10540 | Homo sapiens | 98.3% | 100.00% | 2II_F.1.1 |

| Accession | Accession version | Country | Year of collection | Sequence length | Host | Genome coverage | E gene coverage | Lineage |
|---|---|---|---|---|---|---|---|---|
| PX395856 | PX395856.1 | USA | 2024-10-01 | 10563 | Homo sapiens | 98.5% | 100.00% | 2II_F.1.1 |
| PX447456 | PX447456.1 | Sri Lanka | 2025-01-08 | 10532 | Homo sapiens | 98.2% | 100.00% | 2II_F.1.1 |
| PX447458 | PX447458.1 | Sri Lanka | 2025-01-21 | 10531 | Homo sapiens | 96.2% | 100.00% | 2II_F.1.1 |
| PX447459 | PX447459.1 | Sri Lanka | 2025-04-08 | 10531 | Homo sapiens | 96.8% | 100.00% | 2II_F.1.1 |
| PX447460 | PX447460.1 | Sri Lanka | 2025-05-04 | 10530 | Homo sapiens | 97.2% | 100.00% | 2II_F.1.1 |
| PX447461 | PX447461.1 | Sri Lanka | 2025-05-25 | 10531 | Homo sapiens | 97.4% | 100.00% | 2II_F.1.1 |
| PX447462 | PX447462.1 | Sri Lanka | 2025-06-17 | 10535 | Homo sapiens | 98.2% | 100.00% | 2II_F.1.1 |
| PX447463 | PX447463.1 | Sri Lanka | 2025-07-31 | 10531 | Homo sapiens | 98.2% | 100.00% | 2II_F.1.1 |
| PX447465 | PX447465.1 | Sri Lanka | 2025-01-21 | 10531 | Homo sapiens | 94.2% | 100.00% | 2II_F.1.1 |

| Accession | Accession version | Country | Year of collection | Sequence length | Host | Genome coverage | E gene coverage | Lineage |
|---|---|---|---|---|---|---|---|---|
| PX447466 | PX447466.1 | Sri Lanka | 2025-07-15 | 10530 | Homo sapiens | 94.2% | 100.00% | 2II_F.1.1 |
| PX632458 | PX632458.1 | USA | 2025-10-30 | 10550 | Homo sapiens | 98.4% | 100.00% | 2II_F.1.1 |
| PX701188 | PX701188.1 | Barbados | 2024-01-17 | 10510 | Homo sapiens | 90.2% | 93.70% | 2II_F.1.1 |
| PX701199 | PX701199.1 | Bangladesh | 2024-08-01 | 10655 | Homo sapiens | 99.3% | 100.00% | 2II_F.1.1 |
| OR977071 | OR977071.1 | USA | 2023-10-15 | 10563 | Homo sapiens | 98.5% | 100.00% | 2II_F.1.1 |
| OR977079 | OR977079.1 | USA | 2023-10-20 | 10553 | Homo sapiens | 98.4% | 100.00% | 2II_F.1.1 |
| OR977080 | OR977080.1 | USA | 2023-10-20 | 10476 | Homo sapiens | 97.3% | 100.00% | 2II_F.1.1 |
| OR977083 | OR977083.1 | USA | 2023-10-25 | 10476 | Homo sapiens | 97.7% | 100.00% | 2II_F.1.1 |
| OR977098 | OR977098.1 | USA | 2023-11-14 | 10679 | Homo sapiens | 99.6% | 100.00% | 2II_F.1.1 |

| Accession | Accession version | Country | Year of collection | Sequence length | Host | Genome coverage | E gene coverage | Lineage |
|---|---|---|---|---|---|---|---|---|
| PP204093 | PP204093.1 | United Arab Emirates | 2023-06-08 | 10609 | Homo sapiens | 98.9% | 100.00% | 2II_F.1.1 |
| PP692451 | PP692451.1 | USA | 2023-12-01 | 10585 | Homo sapiens | 98.7% | 100.00% | 2II_F.1.1 |
| PP692452 | PP692452.1 | USA | 2023-12-01 | 10560 | Homo sapiens | 98.5% | 100.00% | 2II_F.1.1 |
| PP709300 | PP709300.1 | USA | 2023-08-12 | 10512 | Homo sapiens | 98.0% | 100.00% | 2II_F.1.1 |
| PP709301 | PP709301.1 | USA | 2023-08-22 | 10604 | Homo sapiens | 98.9% | 100.00% | 2II_F.1.1 |
| PP709306 | PP709306.1 | USA | 2023-11-15 | 10609 | Homo sapiens | 98.9% | 100.00% | 2II_F.1.1 |
| PQ154993 | PQ154993.1 | USA | 2023-09-18 | 10556 | Homo sapiens | 98.4% | 100.00% | 2II_F.1.1 |
| PQ154996 | PQ154996.1 | USA | 2023-10-03 | 10556 | Homo sapiens | 98.4% | 100.00% | 2II_F.1.1 |
| PQ155000 | PQ155000.1 | USA | 2023-10-06 | 10551 | Homo sapiens | 98.4% | 100.00% | 2II_F.1.1 |

| Accession | Accession version | Country | Year of collection | Sequence length | Host | Genome coverage | E gene coverage | Lineage |
| --- | --- | --- | --- | --- | --- | --- | --- | --- |
| PQ155001 | PQ155001.1 | USA | 2023-10-17 | 10512 | Homo sapiens | 98.0% | 100.00% | 2II_F.1.1 |
| PQ155003 | PQ155003.1 | USA | 2023-12-09 | 10580 | Homo sapiens | 98.7% | 100.00% | 2II_F.1.1 |
| PQ155006 | PQ155006.1 | USA | 2024-02-26 | 10585 | Homo sapiens | 98.7% | 100.00% | 2II_F.1.1 |
| PQ248577 | PQ248577.1 | USA | 2024-07-25 | 10605 | Homo sapiens | 97.0% | 100.00% | 2II_F.1.1 |
| OR771189 | OR771189.1 | USA | 2023-09-26 | 10185 | Homo sapiens | 92.7% | 96.80% | 2II_F.1.1 |
| OR771193 | OR771193.1 | USA | 2023-09-30 | 10512 | Homo sapiens | 98.0% | 100.00% | 2II_F.1.1 |
| OR771194 | OR771194.1 | USA | 2023-10-02 | 10607 | Homo sapiens | 98.9% | 100.00% | 2II_F.1.1 |
| OR771196 | OR771196.1 | USA | 2023-10-05 | 10651 | Homo sapiens | 99.3% | 100.00% | 2II_F.1.1 |
| OR821947 | OR821947.1 | USA | 2023-09-26 | 10596 | Homo sapiens | 98.8% | 100.00% | 2II_F.1.1 |

| Accession | Accession version | Country | Year of collection | Sequence length | Host | Genome coverage | E gene coverage | Lineage |
|---|---|---|---|---|---|---|---|---|
| OR821959 | OR821959.1 | USA | 2023-10-12 | 10512 | Homo sapiens | 98.0% | 100.00% | 2II_F.1.1 |
| OM639984 | OM639984.1 | India | 2021-11-16 | 10687 | Homo sapiens | 99.5% | 99.40% | 2II_F.1.1 |
| OP389112 | OP389112.1 | China | 2022-07-25 | 10586 | Homo sapiens | 98.7% | 100.00% | 2II_F.1.1 |
| OP809582 | OP809582.1 | India | 2021-XX-XX | 10593 | Homo sapiens | 98.7% | 100.00% | 2II_F.1.1 |
| OZ484505 | OZ484505.1 | Bangladesh | 2025-11-13 | 10512 | Homo sapiens | 96.2% | 100.00% | 2II_F.1.1 |
| OZ484507 | OZ484507.1 | Bangladesh | 2025-10-16 | 10512 | Homo sapiens | 94.0% | 100.00% | 2II_F.1.1 |
| OZ484508 | OZ484508.1 | Bangladesh | 2025-11-16 | 10512 | Homo sapiens | 94.0% | 100.00% | 2II_F.1.1 |
| OZ484509 | OZ484509.1 | Bangladesh | 2025-10-29 | 10512 | Homo sapiens | 95.5% | 100.00% | 2II_F.1.1 |
| OZ484512 | OZ484512.1 | Bangladesh | 2025-10-29 | 10512 | Homo sapiens | 91.8% | 100.00% | 2II_F.1.1 |

| Accession | Accession version | Country | Year of collection | Sequence length | Host | Genome coverage | E gene coverage | Lineage |
| --- | --- | --- | --- | --- | --- | --- | --- | --- |
| OZ484514 | OZ484514.1 | Bangladesh | 2025-10-23 | 10512 | Homo sapiens | 93.0% | 100.00% | 2II_F.1.1 |
| OZ484518 | OZ484518.1 | Bangladesh | 2025-10-27 | 10512 | Homo sapiens | 94.0% | 100.00% | 2II_F.1.1 |
| OZ484492 | OZ484492.1 | Bangladesh | 2025-10-29 | 10512 | Homo sapiens | 95.7% | 100.00% | 2II_F.1.1 |
| OZ484495 | OZ484495.1 | Bangladesh | 2025-08-25 | 10512 | Homo sapiens | 91.8% | 100.00% | 2II_F.1.1 |
| OZ484496 | OZ484496.1 | Bangladesh | 2025-10-13 | 10512 | Homo sapiens | 94.0% | 100.00% | 2II_F.1.1 |
| OZ484499 | OZ484499.1 | Bangladesh | 2025-11-02 | 10512 | Homo sapiens | 90.0% | 100.00% | 2II_F.1.1 |

### Figure S3. Time-scaled phylogenetic analysis of DENV2 focusing on 2II_F.1.1.2.

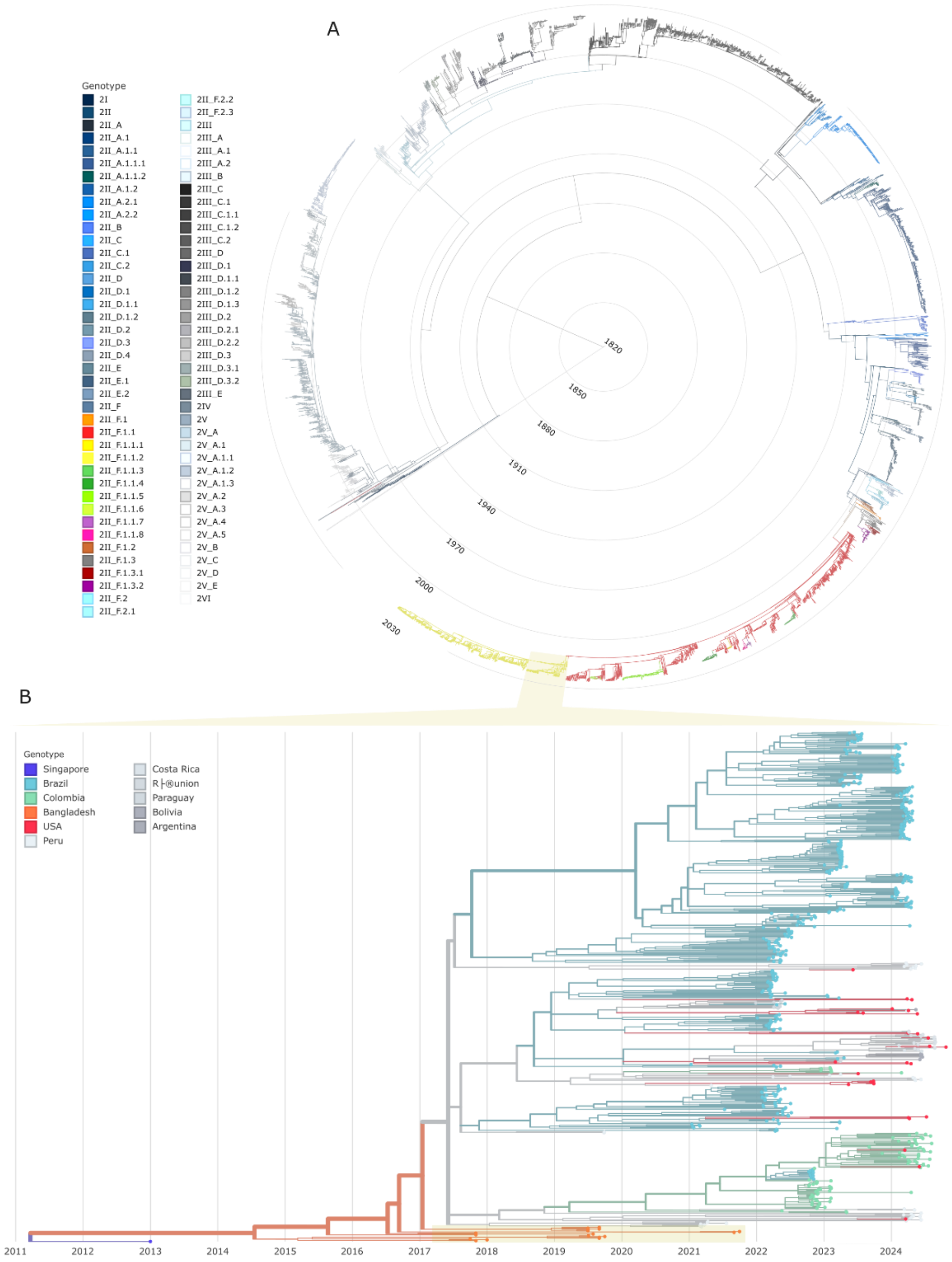

**Figure S3. Time-scaled phylogenetic analysis of DENV2 focusing on 2II_F.1.1.2.** **(A)** Time-resolved maximum-likelihood phylogenetic tree of global DENV2 genomes generated using the Nextstrain workflow. Shading indicates the lineage 2II_F.1.1.2 subclade. **(B)** Enlarged view of the clade 2II_F.1.1.2 containing genomes from Bangladesh. Locations indicate where samples were collected.

### Figure S4. Time-scaled phylogenetic analysis of DENV2 focusing on 2II_A.2.1.

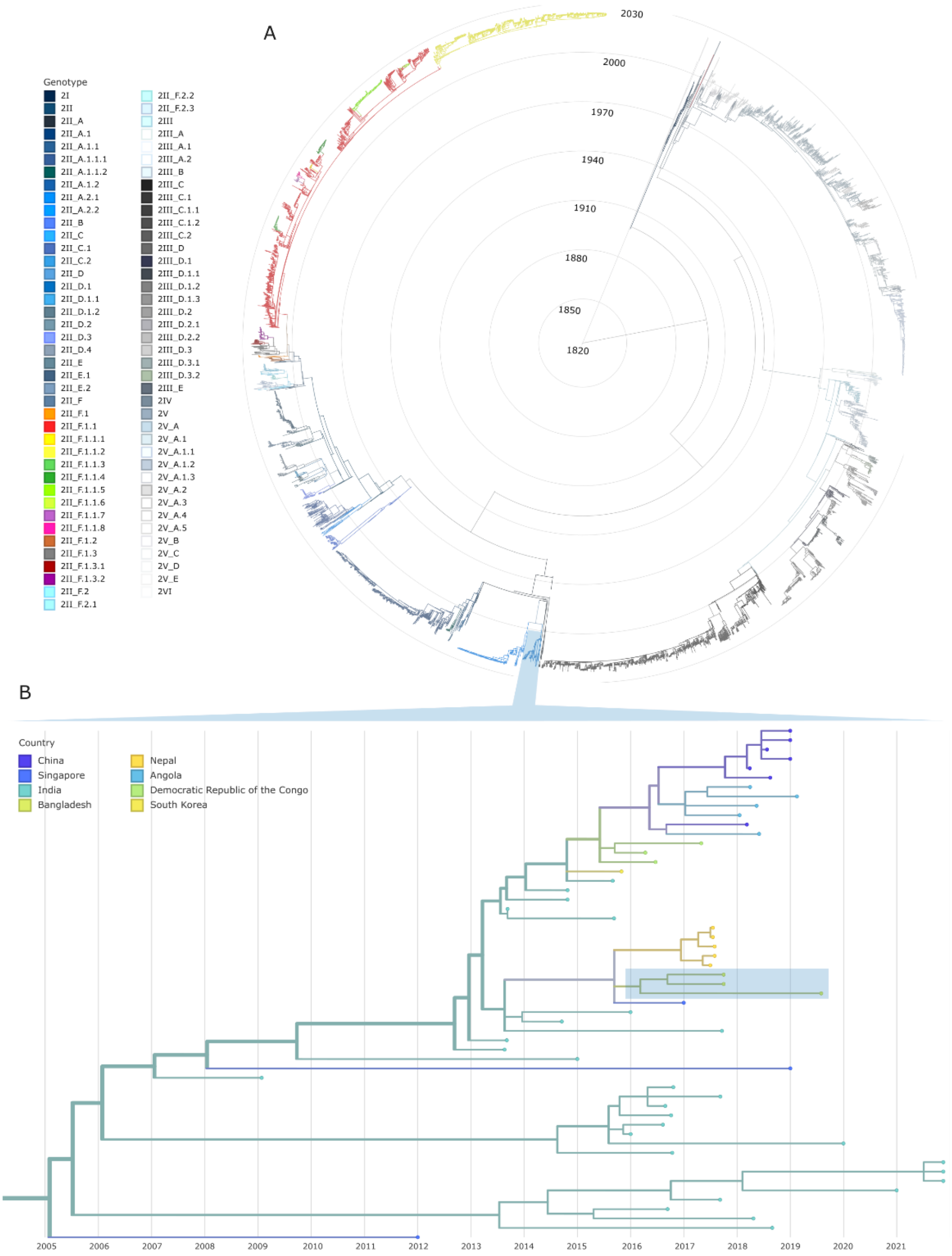

**Figure S4. Time-scaled phylogenetic analysis of DENV2 focusing on 2II_A.2.1.** **(A)** Time-resolved maximum-likelihood phylogenetic tree of global DENV2 genomes generated using the Nextstrain workflow. Shading indicates the lineage 2II_A.2.1 subclade. **(B)** Enlarged view of the clade 2II_A.2.1 containing genomes from Bangladesh. Locations indicate where samples were collected.

Figure S5. Lineage distribution and time-scaled phylogenetic analysis of DENV1.

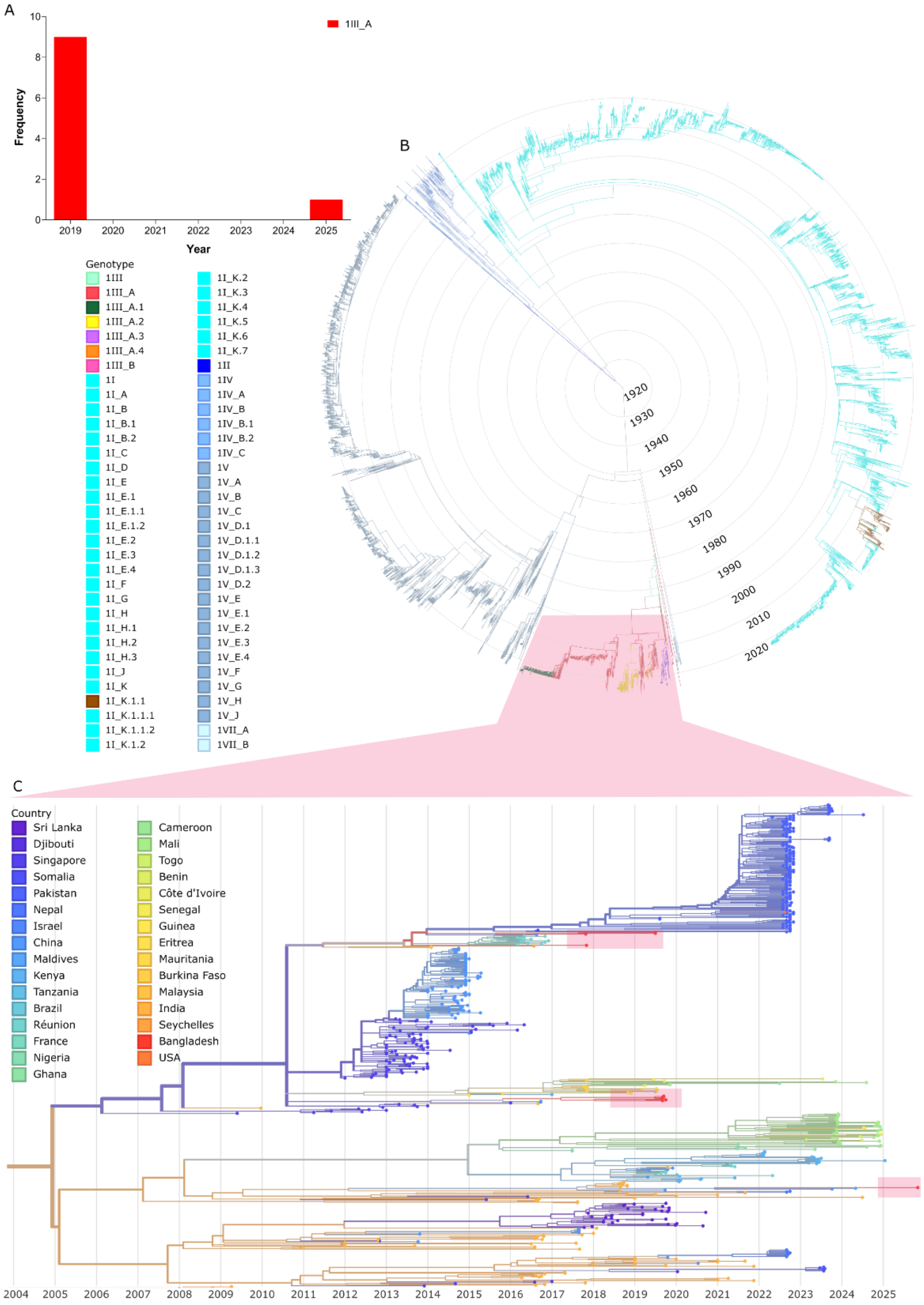

**Figure S5. Lineage distribution and time-scaled phylogenetic analysis of DENV1.** **(A)** Annual distribution of DENV1 lineages among the 10 genomes generated in this study. **(B)** Time-resolved maximum-likelihood phylogenetic tree of global DENV1 genomes generated using the Nextstrain workflow. Shading indicates the lineage 1III_A subclade. **(C)** Enlarged view of the clade 1III_A containing genomes from Bangladesh. Locations indicate where samples were collected.

Figure S6. Time-scaled phylogenetic analysis of DENV1 focusing on 1I_K.1.1.

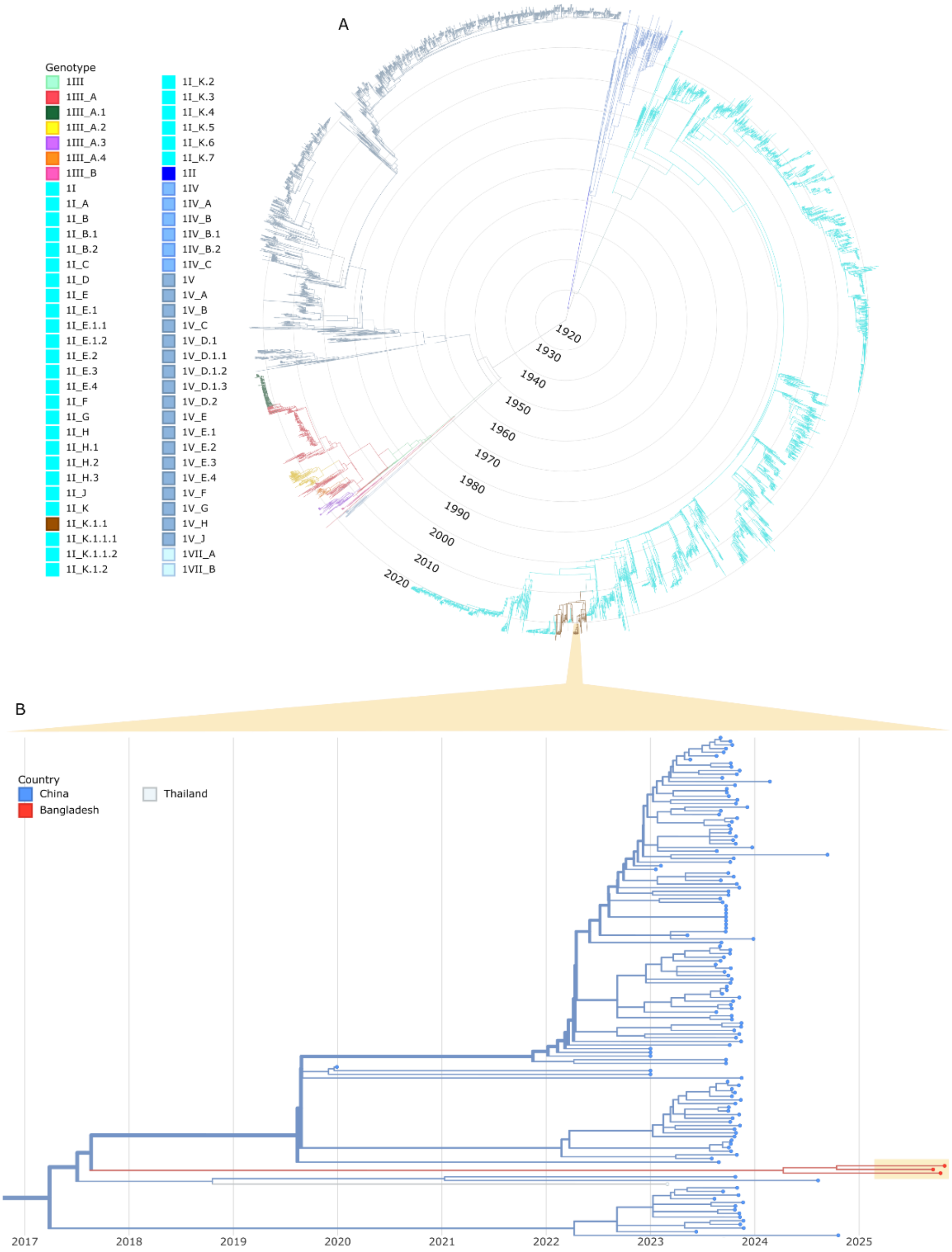

**Figure S6. Time-scaled phylogenetic analysis of DENV1 focusing on 1I_K.1.1.** **(A)** Time-resolved maximum-likelihood phylogenetic tree of global DENV1 genomes generated using the Nextstrain workflow. Shading indicates the lineage 1I_K.1.1 subclade. **(B)** Enlarged view of the clade 1I_K.1.1 containing genomes from Bangladesh. Locations indicate where samples were collected.

### Figure S7. Lineage distribution and time-scaleds phylogenetic analysis of DENV4.

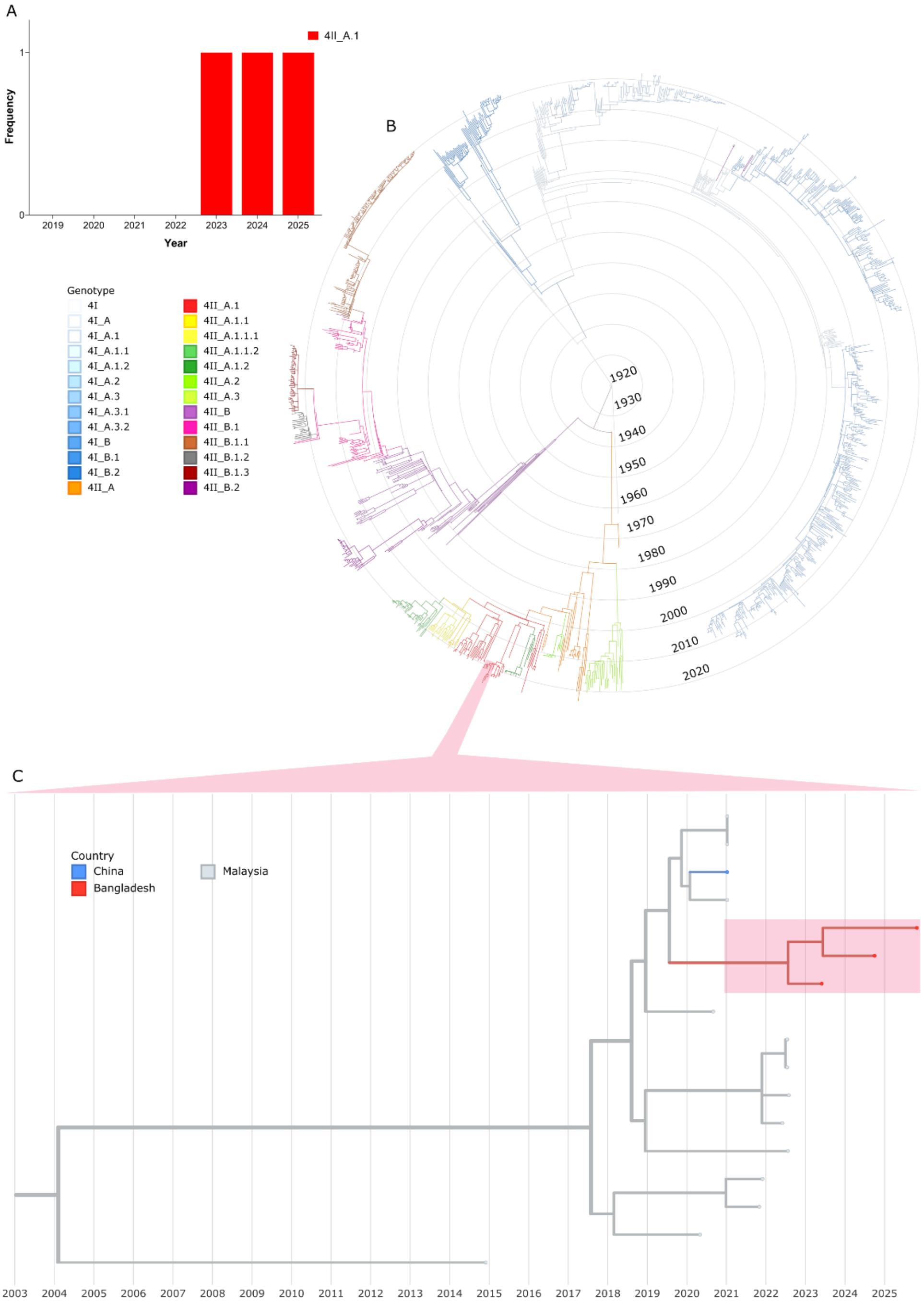

**Figure S7. Lineage distribution and time-scaled phylogenetic analysis of DENV4. (A)** Annual distribution of DENV4 lineages among the three genomes generated in this study. **(B)** Time-resolved maximum-likelihood phylogenetic tree of global DENV4 genomes generated using the Nextstrain workflow. Shading indicates the lineage 4II_A.1 subclade. **(C)** Enlarged view of the clade 4II_A.1 containing genomes from Bangladesh. Locations indicate where samples were collected.

### Figure S8. Variation in the envelope protein of DENV3 lineage 3I_A.2 in Bangladesh.

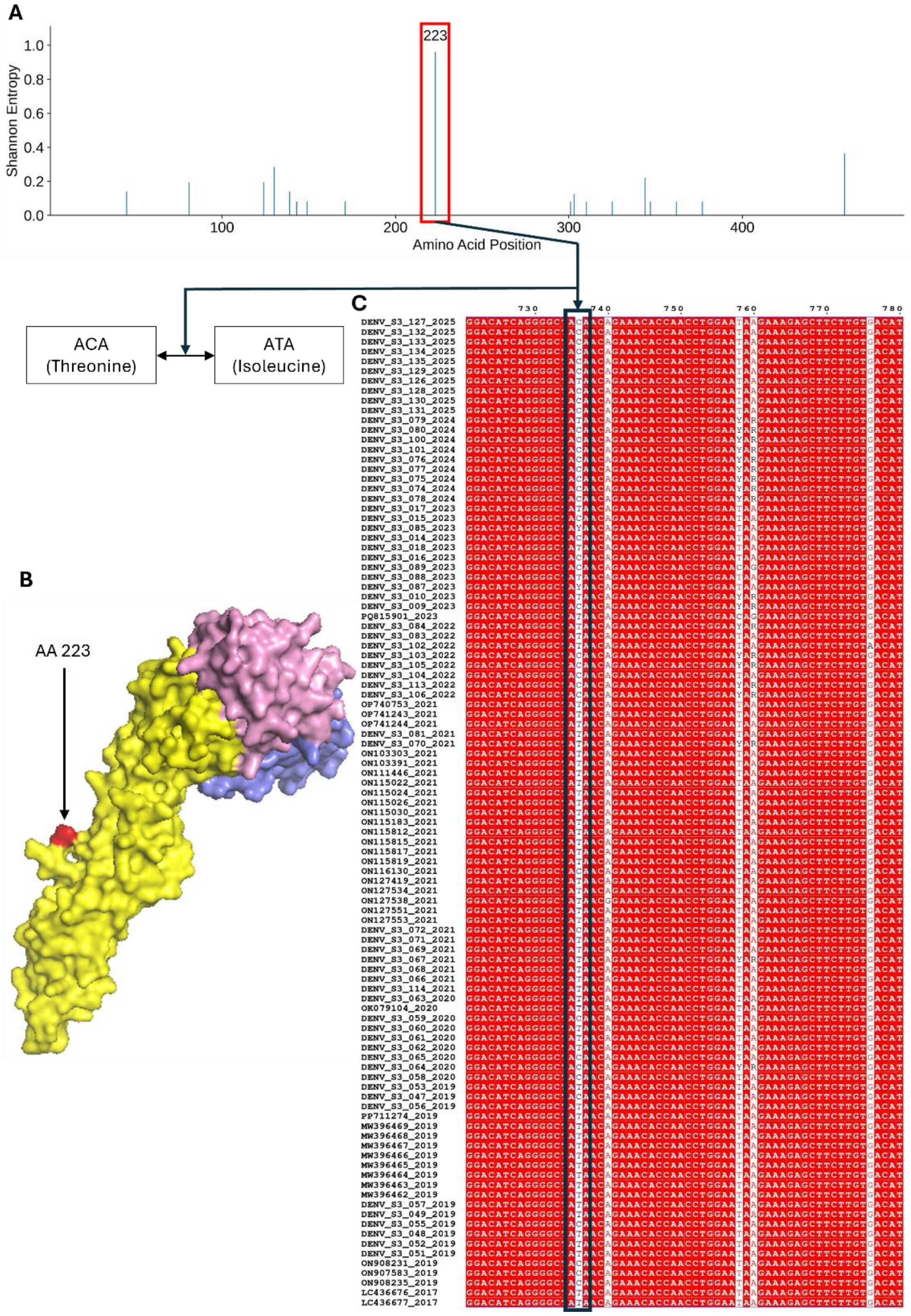

**Figure S8. Variation in the envelope protein of DENV3 lineage 3I_A.2 in Bangladesh. (A)** Amino acid diversity peaked (~0.9) at position 223. **(B)** Position 223 is on the surface of the predicted protein. **(C)** Both threonine and isoleucine occurred at this position, with no clear trend over time.

Figure S9. Variation in the envelope protein of DENV2 lineage 2II_F.1.1 in Bangladesh.

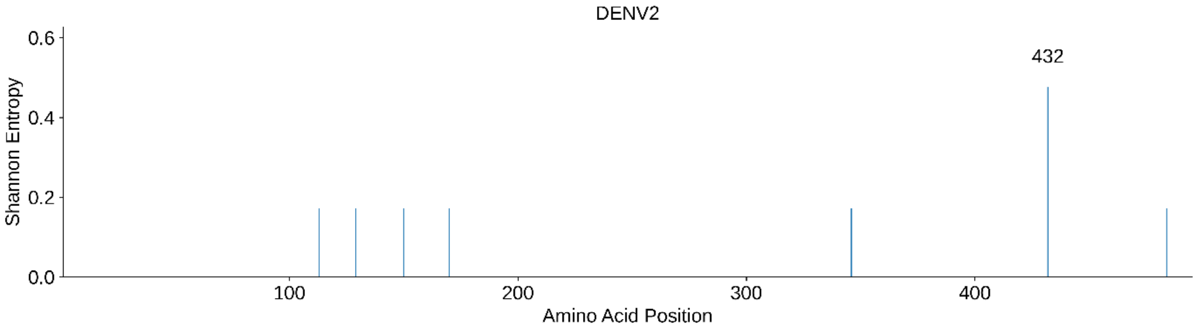

**Figure S9. Variation in the envelope protein of DENV2 lineage 2II_F.1.1 in Bangladesh.** Diversity was highest (~0.5) at position 432 in the stem region. Higher entropy indicates a greater mixture of amino acids at the same position across genomes.

**Table S9. Public genomes from Bangladesh included in envelope protein analyses**

| Accession | Accession version | Country | Year of collection | Sequence length | Host | Genome coverage | E gene coverage | Lineage |
|---|---|---|---|---|---|---|---|---|
| **DENV1** | | | | | | | | |
| OZ484511 | OZ484511.1 | Bangladesh | 2025-10-27 | 10477 | Homo sapiens | 92.7% | 100.0% | 1I_K.1.1 |
| OZ484510 | OZ484510.1 | Bangladesh | 2025-10-13 | 10477 | Homo sapiens | 92.7% | 100.0% | 1I_K.1.1 |
| OZ484502 | OZ484502.1 | Bangladesh | 2025-09-17 | 10477 | Homo sapiens | 92.7% | 100.0% | 1I_K.1.1 |
| LC436668 | LC436668.1 | Bangladesh | 2017-11-XX | 10673 | Homo sapiens | 99.6% | 100.0% | 1III_A |
| LC436667 | LC436667.1 | Bangladesh | 2017-10-XX | 10673 | Homo sapiens | 99.6% | 100.0% | 1III_A |
| **DENV2** | | | | | | | | |
| PX701199 | PX701199.1 | Bangladesh | 2024-08-01 | 10655 | Homo sapiens | 99.3% | 100.0% | 2II_F.1.1 |
| OZ484505 | OZ484505.1 | Bangladesh | 2025-11-13 | 10512 | Homo sapiens | 96.2% | 100.0% | 2II_F.1.1 |
| OZ484507 | OZ484507.1 | Bangladesh | 2025-10-16 | 10512 | Homo sapiens | 94.0% | 100.0% | 2II_F.1.1 |

| Accession | Accession version | Country | Year of collection | Sequence length | Host | Genome coverage | E gene coverage | Lineage |
| --- | --- | --- | --- | --- | --- | --- | --- | --- |
| OZ484508 | OZ484508.1 | Bangladesh | 2025-11-16 | 10512 | Homo sapiens | 94.0% | 100.0% | 2II_F.1.1 |
| OZ484509 | OZ484509.1 | Bangladesh | 2025-10-29 | 10512 | Homo sapiens | 95.5% | 100.0% | 2II_F.1.1 |
| OZ484512 | OZ484512.1 | Bangladesh | 2025-10-29 | 10512 | Homo sapiens | 91.8% | 100.0% | 2II_F.1.1 |
| OZ484514 | OZ484514.1 | Bangladesh | 2025-10-23 | 10512 | Homo sapiens | 93.0% | 100.0% | 2II_F.1.1 |
| OZ484518 | OZ484518.1 | Bangladesh | 2025-10-27 | 10512 | Homo sapiens | 94.0% | 100.0% | 2II_F.1.1 |
| OZ484492 | OZ484492.1 | Bangladesh | 2025-10-29 | 10512 | Homo sapiens | 95.7% | 100.0% | 2II_F.1.1 |
| OZ484495 | OZ484495.1 | Bangladesh | 2025-08-25 | 10512 | Homo sapiens | 91.8% | 100.0% | 2II_F.1.1 |
| OZ484496 | OZ484496.1 | Bangladesh | 2025-10-13 | 10512 | Homo sapiens | 94.0% | 100.0% | 2II_F.1.1 |
| OZ484499 | OZ484499.1 | Bangladesh | 2025-11-02 | 10512 | Homo sapiens | 90.0% | 100.0% | 2II_F.1.1 |
| **DENV3** | | | | | | | | |

| Accession | Accession version | Country | Year of collection | Sequence length | Host | Genome coverage | E gene coverage | Lineage |
| --- | --- | --- | --- | --- | --- | --- | --- | --- |
| PP711274 | PP711274.1 | Bangladesh | 2019-08-13 | 10707 | Homo sapiens | 100.0% | 100.0% | 3I_A.2 |
| OK079104 | OK079104.1 | Bangladesh | 2020-11-24 | 10602 | Homo sapiens | 98.4% | 100.0% | 3I_A.2 |
| ON103303 | ON103303.1 | Bangladesh | 2021-08-XX | 10661 | Homo sapiens | 99.6% | 100.0% | 3I_A.2 |
| ON103391 | ON103391.1 | Bangladesh | 2021-08-XX | 10668 | Homo sapiens | 99.6% | 100.0% | 3I_A.2 |
| ON111446 | ON111446.1 | Bangladesh | 2021-08-XX | 10651 | Homo sapiens | 99.5% | 100.0% | 3I_A.2 |
| ON115022 | ON115022.1 | Bangladesh | 2021-08-XX | 10652 | Homo sapiens | 99.5% | 100.0% | 3I_A.2 |
| ON115024 | ON115024.1 | Bangladesh | 2021-08-XX | 10652 | Homo sapiens | 99.5% | 100.0% | 3I_A.2 |
| ON115026 | ON115026.1 | Bangladesh | 2021-08-XX | 10649 | Homo sapiens | 99.5% | 100.0% | 3I_A.2 |
| ON115030 | ON115030.1 | Bangladesh | 2021-08-XX | 10669 | Homo sapiens | 99.6% | 100.0% | 3I_A.2 |

| Accession | Accession version | Country | Year of collection | Sequence length | Host | Genome coverage | E gene coverage | Lineage |
| --- | --- | --- | --- | --- | --- | --- | --- | --- |
| ON115183 | ON115183.1 | Bangladesh | 2021-08-XX | 10667 | Homo sapiens | 99.6% | 100.0% | 3I_A.2 |
| ON115812 | ON115812.1 | Bangladesh | 2021-08-XX | 10637 | Homo sapiens | 99.3% | 100.0% | 3I_A.2 |
| ON115815 | ON115815.1 | Bangladesh | 2021-08-XX | 10663 | Homo sapiens | 99.6% | 100.0% | 3I_A.2 |
| ON115817 | ON115817.1 | Bangladesh | 2021-08-XX | 10354 | Homo sapiens | 96.7% | 100.0% | 3I_A.2 |
| ON115819 | ON115819.1 | Bangladesh | 2021-08-XX | 10650 | Homo sapiens | 99.5% | 100.0% | 3I_A.2 |
| ON116130 | ON116130.1 | Bangladesh | 2021-08-XX | 10348 | Homo sapiens | 96.6% | 100.0% | 3I_A.2 |
| ON127419 | ON127419.1 | Bangladesh | 2021-08-XX | 10655 | Homo sapiens | 99.5% | 100.0% | 3I_A.2 |
| ON127534 | ON127534.1 | Bangladesh | 2021-08-XX | 10654 | Homo sapiens | 99.5% | 100.0% | 3I_A.2 |
| ON127538 | ON127538.1 | Bangladesh | 2021-08-XX | 10642 | Homo sapiens | 99.4% | 100.0% | 3I_A.2 |

| Accession | Accession version | Country | Year of collection | Sequence length | Host | Genome coverage | E gene coverage | Lineage |
|---|---|---|---|---|---|---|---|---|
| ON127551 | ON127551.1 | Bangladesh | 2021-08-XX | 10649 | Homo sapiens | 99.5% | 100.0% | 3I_A.2 |
| ON127553 | ON127553.1 | Bangladesh | 2021-08-XX | 10465 | Homo sapiens | 97.7% | 100.0% | 3I_A.2 |
| ON907583 | ON907583.1 | Bangladesh | 2019-06-07 | 10606 | Homo sapiens | 99.1% | 100.0% | 3I_A.2 |
| ON908231 | ON908231.1 | Bangladesh | 2019-06-10 | 10641 | Homo sapiens | 99.4% | 100.0% | 3I_A.2 |
| ON908235 | ON908235.1 | Bangladesh | 2019-06-07 | 10641 | Homo sapiens | 99.4% | 100.0% | 3I_A.2 |
| OP740753 | OP740753.1 | Bangladesh | 2021-10-XX | 10645 | Homo sapiens | 99.4% | 100.0% | 3I_A.2 |
| OP741243 | OP741243.1 | Bangladesh | 2021-10-XX | 10602 | Homo sapiens | 98.4% | 100.0% | 3I_A.2 |
| OP741244 | OP741244.1 | Bangladesh | 2021-10-XX | 10610 | Homo sapiens | 98.6% | 100.0% | 3I_A.2 |
| MW396462 | MW396462.1 | Bangladesh | 2019-07-01 | 10400 | Homo sapiens | 97.1% | 100.0% | 3I_A.2 |

| Accession | Accession version | Country | Year of collection | Sequence length | Host | Genome coverage | E gene coverage | Lineage |
|---|---|---|---|---|---|---|---|---|
| MW396463 | MW396463.1 | Bangladesh | 2019-07-02 | 10444 | Homo sapiens | 97.5% | 100.0% | 3I_A.2 |
| MW396464 | MW396464.1 | Bangladesh | 2019-07-03 | 10680 | Homo sapiens | 99.7% | 99.8% | 3I_A.2 |
| MW396465 | MW396465.1 | Bangladesh | 2019-07-04 | 10707 | Homo sapiens | 100.0% | 100.0% | 3I_A.2 |
| MW396466 | MW396466.1 | Bangladesh | 2019-07-05 | 10702 | Homo sapiens | 99.9% | 100.0% | 3I_A.2 |
| MW396467 | MW396467.1 | Bangladesh | 2019-07-06 | 10444 | Homo sapiens | 97.5% | 100.0% | 3I_A.2 |
| MW396468 | MW396468.1 | Bangladesh | 2019-07-07 | 10707 | Homo sapiens | 100.0% | 100.0% | 3I_A.2 |
| MW396469 | MW396469.1 | Bangladesh | 2019-08-01 | 10668 | Homo sapiens | 99.6% | 99.8% | 3I_A.2 |
| PQ815901 | PQ815901.1 | Bangladesh | 2023-09-29 | 10678 | Homo sapiens | 99.7% | 100.0% | 3I_A.2 |
| LC436676 | LC436676.1 | Bangladesh | 2017-10-XX | 10666 | Homo sapiens | 99.6% | 100.0% | 3I_A.2 |

| Accession | Accession version | Country | Year of collection | Sequence length | Host | Genome coverage | E gene coverage | Lineage |
|---|---|---|---|---|---|---|---|---|
| LC436677 | LC436677.1 | Bangladesh | 2017-10-XX | 10666 | Homo sapiens | 99.6% | 100.0% | 3I_A.2 |
| **DENV4** | | | | | | | | |
| OZ484503 | OZ484503.1 | Bangladesh | 2025-10-27 | 10511 | Homo sapiens | 95.3% | 97.2% | 4II_A.1 |

**Table S10. Envelope protein domain boundaries**

| | **DENV1** | **DENV2** | **DENV3** | **DENV4** |
|---|---|---|---|---|
| **EDI** | 1-51 | 1-51 | 1-51 | 1-52 |
| **EDII** | 52-132 | 52-131 | 52-131 | 53-131 |
| **EDI** | 133-192 | 132-193 | 132-191 | 132-192 |
| **EDII** | 193-274 | 194-279 | 192-277 | 193-280 |
| **EDI** | 275-299 | 280-296 | 278-294 | 281-295 |
| **EDIII** | 300-397 | 297-394 | 295-392 | 296-395 |
| **STEM** | 398-447 | 395-447 | 393-447 | 396-447 |
| **TM** | 448-495 | 448-495 | 448-495 | 448-495 |
| Reference | [12] | [13] | [14] | [15] |

**Table S11. Envelope protein differences relative to TV005 and TAK-003 reference strains**

| **TV005** | | | | **TAK-003** | | | |
|---|---|---|---|---|---|---|---|
| **Location** | **% substitution** | | **References** | **Location** | **% substitution** | | **References** |
| **DENV1** | | | | | | | |
| N8S | 20 | | | N8S | 20 | | |
| D37N | 80 | | | N37D | 20 | | |
| N52D | 20 | | | N52D | 20 | | |
| V55I | 7 | | | V55I | 7 | | |
| I61V | 20 | | | I61V | 20 | | |
| T88A | 100 | | | I114L | 80 | | |
| I114L | 80 | | | T155S | 20 | | |
| T155S | 20 | | | T161I | 80 | | |
| T161I | 80 | | | S171T | 20 | | |
| S171T | 20 | | | T180A | 100 | | |
| E202K | 100 | | | R204K | 100 | | |
| K203E | 100 | | | M297V | 80 | | |
| S272T | 100 | | | V324I | 20 (100 for 1I_K.1.1) | * | [16] |
| M297V | 80 | | | F337I | 80 (100 for 1III_A) | * | [17] |
| V324I | 20 (100 for 1I_K.1.1) | * | [16] | A345V | 100 | * | [18,19] |
| F337I | 80 (100 for 1III_A) | * | [17] | A369T | 80 | | |
| S339T | 100 | | | V380I | 100 | * | [16] |
| A369T | 80 | | | M432V | 100 | | |
| V380I | 100 | * | [16] | V439I | 20 | | |
| I436V | 100 | | | T442S | 7 | | |
| I439V | 80 | | | I461V | 20 | | |

| **TV005** | | | | **TAK-003** | | | |
| --- | --- | --- | --- | --- | --- | --- | --- |
| T442S | 7 | | | N472S | 100 | | |
| I461V | 20 | | | M478T | 100 | | |
| M484L | 20 | | | M484L | 20 | | |
| **DENV2** | | | | | | | |
| E47K | 100 | | | M6I | 100 | | |
| Q52H | 100 | | | Q52H | 100 | | |
| D71A | 100 | | | E71A | 100 | | |
| I113V | 3 | | | I113V | 3 | | |
| K126E | 100 | | | R120T | 100 | | |
| V129T/V129I | 100 | | | V129T/V129I | 100 | | |
| H149N | 100 | | | H149N | 100 | | |
| A150T | 3 | | | A150T | 3 | | |
| I164V | 100 | | | I164V | 100 | | |
| I170V | 3 | | | I170V | 3 | | |
| I322V | 100 | * | [20,21] | I181V | 100 | | |
| H346Y | 3 | | | I196M | 100 | | |
| N390S | 100 | | | I322V | 100 | * | [20,21] |
| I402F | 100 | | | H346Y | 3 | | |
| I432V | 10 | | | N390S | 100 | | |
| I454T | 100 | | | I432V | 10 | | |
| I462V | 100 | | | I462V | 100 | | |
| V484G | 3 | | | T478S | 100 | | |
| -- | -- | | | I484V/I484G | 100 | | |
| **DENV3** | | | | | | | |
| L45R | 2 | | | L45R | 2 | | |
| I81T | 3 | | | I81T | 3 | | |
| H90Y | 100 | | | S124L | 97 | | |
| S124L | 97 | | | V130I | 5 | | |

| **TV005** | | | | **TAK-003** | | | |
| --- | --- | --- | --- | --- | --- | --- | --- |
| V130I | 5 | | | V139I | 2 | | |
| V139I | 2 | | | V143M | 1 | | |
| V143M | 1 | | | H149R | 1 | | |
| H149R | 1 | | | S164P | 100 | | |
| A171V | 1 | | | A171V | 1 | | |
| T223I | 60 | | | T223I | 60 | | |
| K231R | 2 | | | K225E | 100 | | |
| T270N | 1 | | | R231K | 98 | | |
| L301S | 100 | * | [22] | T270N | 1 | | |
| A303T | 1 | | | L271S | 100 | | |
| V310I | 1 | | | L301S | 100 | * | [22] |
| A344S/A344T | 3 | | | T303A | 99 | | |
| G347S | 1 | | | V310I | 1 | | |
| P362L | 99 | * | [23] | A344S/A344T | 3 | | |
| V377I | 99 | | | G347S | 1 | | |
| K383N | 1 | | | P362L | 99 | * | [23] |
| V459I | 7 | | | V377I | 99 | | |
| -- | -- | | | K383N | 1 | | |
| -- | -- | | | R392K | 100 | | |
| -- | -- | | | V459I | 7 | | |
| -- | -- | | | A479V | 100 | | |
| -- | -- | | | V489A | 100 | | |
| **DENV4** | | | | | | | |
| S120L | 100 | | | A162T | 25 | | |
| A162T | 25 | | | Y233H | 75 | | |
| M163T | 100 | | | P303S | 100 | | |
| Y233H | 75 | | | L357F | 100 | | |
| L357F | 100 | | | A364I | 100 | | |

| **TV005** | | | | **TAK-003** | |
|---|---|---|---|---|---|
| V364I | 100 | | | N384D | 100 |
| N384D | 100 | | | L429F | 100 |
| F461L | 100 | | | F461L | 100 |
